# Population-scale whole-genome sequencing of Emiratis enables a genomics-driven kidney genetic screening programme

**DOI:** 10.64898/2026.12.22.26371194

**Authors:** Conor Cremin, Areej Saud Alghamdi, Tiago R. Magalhaes, Daniel M. Sanchez, Haiguo Wu, Budour Khalid Omar Muhsin Alkaf, Ahmed Alshehhi, Amna Alsuwaidi, Donal Joseph O’Shea, Judith Arres Reche, Vinay Ramdas Kusuma, Mohamed Al Ameri, Wadha Mohammed, Sahar Al Marzooqi, Gurunath Katagi, Raony Guimaraes Correa Do Carmo Lisboa Cardenas, Santosh Elavalli, Senchao Zhang, Stephen Geoffrey Holt, Javier Quilez, Mohamed Yahya Al Seiari

## Abstract

Chronic kidney disease (CKD) affects one in five adults across the Middle East, yet the rare variant architecture of CKD in Arab populations remains uncharacterised. Here, we link whole-genome sequencing of 198,862 Emiratis to longitudinal electronic health records, applying KDIGO phenotyping to define 11,642 cases and 187,220 controls. Association analysis across a 625-gene nephropathy panel identified 1,114 qualifying variants, 264 of them novel and absent from gnomAD and ClinVar. We identify 16 CKD-associated genes (FDR < 0.05; 10 Bonferroni-significant) across actionable pathways. Consanguinity amplifies homozygous burden 17-fold above Hardy-Weinberg expectations. Among cases, 403 (3.5%) carried enriched Tier A CKD-compatible genotypes informing gene-specific management. A further 1,038 individuals under 40 without CKD carry Tier A CKD-compatible genotypes, including 253 with pathogenic or loss-of-function variants, eligible for early preventive intervention. These findings provide the variant catalogue and clinical framework for the DOH Kidney Genetic Screening programme launched across SEHA in Abu Dhabi.

## Introduction

The Emirati Genome Program (EGP) is sequencing the genomes of over one million Emirati nationals and is linking these data to longitudinal electronic health records (EHR) across the health system, enabling nationwide genetic screening and clinical research programmes [1–4]. These include the Kidney Genetic Screening (KGS) programme, endorsed by the Department of Health - Abu Dhabi (DOH). The programme launched initially at SEHA Kidney Care clinics across the Abu Dhabi Emirate, with planned expansion to other specialised kidney care centres. The KGS programme aims to improve chronic kidney disease (CKD) management by using genomic data to increase diagnostic yield, support cascade testing of at-risk family members, and guide gene-specific preventive treatment.

CKD is a major global health burden, contributing to 11.5% of cardiovascular deaths worldwide [5]. Its impact is greatest across north Africa and the Middle East, where CKD affects one in five adults, the highest age-standardised prevalence of any world region (18.0% versus a 14.2% global average) [5]. This regional burden is reflected in the UAE [6]. A fraction of Emirati patients present at an early age or with phenotypes inconsistent with diabetes or hypertension [6], which may indicate undiagnosed monogenic disease or a genetic contribution not captured by diabetic or hypertensive risk alone [7].

More than 600 genes have been associated with monogenic forms of CKD, and Groopman et al. [8] established the diagnostic utility of exome sequencing for kidney disease. Pathogenic variants in these genes are identified in 9-17% of CKD cases tested in clinical cohorts [8,9], and a molecular diagnosis alters clinical surveillance in 44% and treatment in 20% of diagnosed patients [10]. These findings have prompted formal genetic testing programmes for CKD in several health systems [11,12], establishing a precedent for genomic testing as a tool to improve kidney disease management.

A central pillar of the KGS programme is gene selection and variant calibration for the Emirati population. The programme used in-silico screening of 625 nephropathy-associated genes from EGP whole-genome sequencing (WGS) data. While screening for variants classified as pathogenic or likely pathogenic (P/LP) in ClinVar is common clinical practice, the evidence underpinning these classifications derives largely from European-ancestry populations but may not be representative of Emiratis. Variants of uncertain significance (VUS) and novel variants, whose contribution to CKD in Arab populations has not been systematically quantified, may account for a substantial fraction of genetic CKD burden in the Emirati population. This gap reflects the under-representation of Arab ancestry across major genomic reference databases [13,14] and the scarcity of WGS studies of CKD in Arab populations [5,13,15], leaving the KGS programme without the population-specific evidence needed to translate variant findings into clinical action.

Here we report the first population-scale WGS study of CKD in an Arab population, comprising 198,862 Emiratis from the EGP with linked longitudinal EHR data. We applied Kidney Disease: Improving Global Outcomes (KDIGO) definitions to define CKD cases (comprising estimated glomerular filtration rate (eGFR) and albuminuria) and controls from ten years of electronic health records, characterise the rare variant architecture of CKD across a 625-gene nephropathy panel, provide a population-specific variant catalogue to inform the KGS programme, and outline a genomics-driven clinical framework for CKD management and prevention across the UAE healthcare system (Fig. 1a-c).

**Fig. 1:**
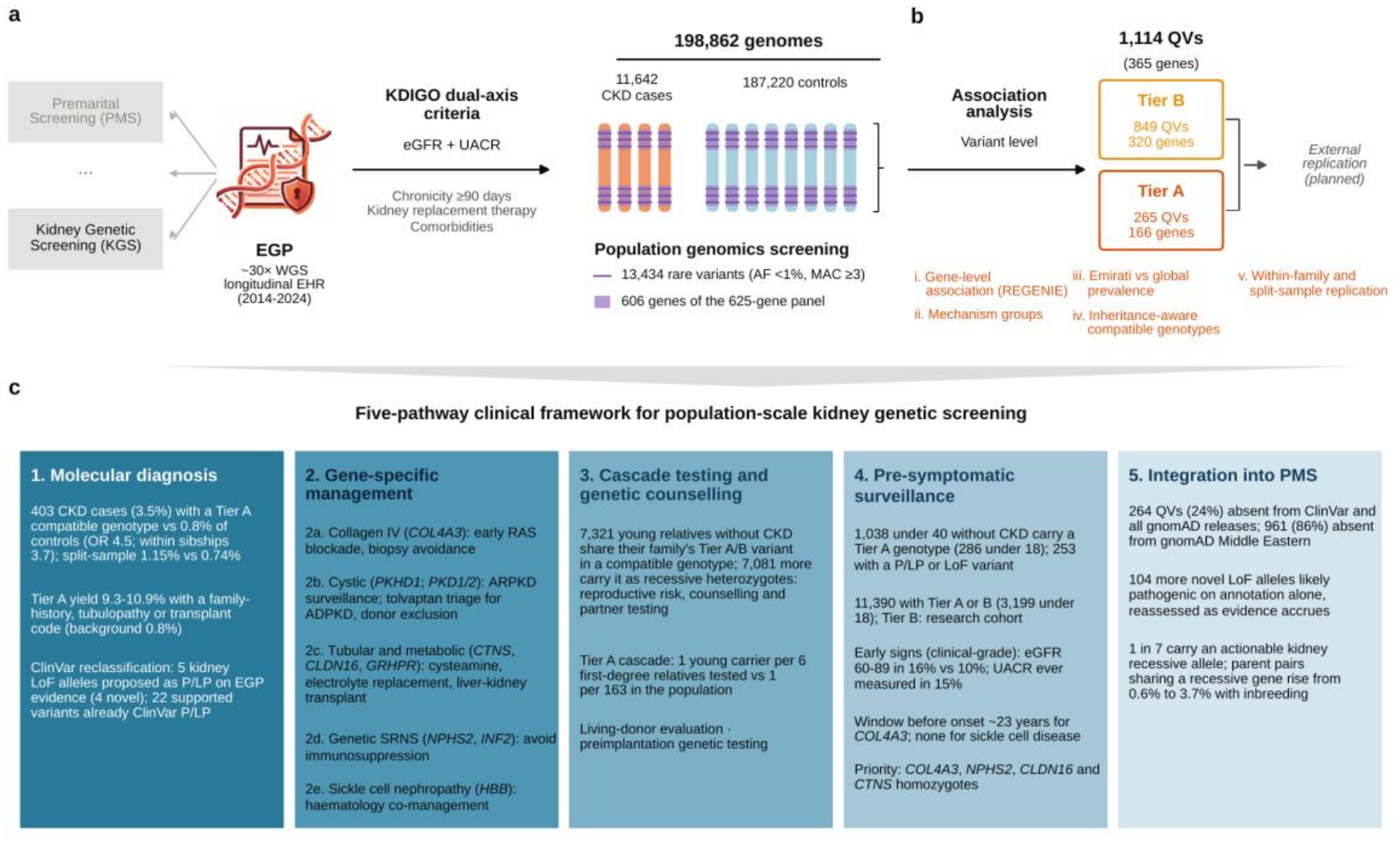
Study design, analytical framework and clinical translation. **a**, The Emirati Genome Program (EGP) links whole-genome sequencing to electronic health records (2014-2024). KDIGO criteria on the filtration (eGFR) and albuminuria (UACR) axes, with chronicity of at least 90 days, or a record of kidney replacement therapy, identified 11,642 CKD cases and 187,220 controls among 198,862 sequenced Emiratis. Rare variants (allele frequency below 1%, minor allele count at least 3) were analysed in the 606 genes of the 625-gene nephropathy panel with sequence coordinates. **b**, Variant-level association defined 1,114 qualifying variants (QVs) in 365 genes: Tier A (265 QVs in 166 genes; Fisher *P* < 0.05 with the lower 95% confidence bound of the odds ratio above 1) and Tier B (849 QVs in 320 genes; ultra-rare and enriched in cases without variant-level significance). Both tiers were analysed by (i) gene-level association, (ii) mechanism group, (iii) frequency against global references, (iv) inheritance-aware compatible genotypes and (v) within-family and split-sample replication. **c**, Five-pathway clinical framework: (1) confirmatory molecular diagnosis; (2) gene-specific management; (3) cascade testing of relatives; (4) pre-symptomatic surveillance of people under 40 without CKD; (5) integration with premarital screening (PMS).

## Results

### Dual-axis phenotyping identifies 11,642 CKD cases and 187,220 controls

We selected EGP participants with linked WGS and EHR data in PhenoEGP who met the case or control definition and passed quality control, yielding 198,862 individuals (Methods). Applying KDIGO eGFR and albuminuria criteria [16] we identified 11,642 CKD cases and 187,220 controls (Fig. 1a). Cases were ascertained through reduced eGFR (4,687; 40.3%), albuminuria (4,740; 40.7%), both axes (2,042; 17.5%), or a record of kidney failure or kidney replacement therapy alone (173; 1.5%; Supplementary Table 1). Filtration-only (eGFR) ascertainment would have missed 40.7% of cases. ICD codes captured only 55.0% of KDIGO-confirmed cases (6,406 of 11,642; Extended Data Table 1). Among confirmed cases, 690 had a documented kidney transplant and 499 were on dialysis without a transplant record.

Cases had a median age of 55 years (IQR 36-70), with 3,314 (28.5%) younger than 40 at latest assessment. Controls were younger (median 31 years (IQR 20-43)) and 60,340 (32.2%) of them were 40 years or older. Females were over-represented among cases (55.7% versus 51.8% of controls). CKD comorbidities like diabetes, hypertension and obesity were higher in cases (Extended Data Table 1).

Principal component analysis (PCA) showed no major case-control stratification (Extended Data Fig. 1a-c). CKD cases had higher inbreeding coefficients than controls (median *F* 0.034 vs 0.028; *P* = 1.2 × 10⁻¹⁹; Extended Data Fig. 1d), and 31.1% of cases had *F* ≥ 0.0625 (first-cousin threshold); Principal component 1 (PC1) correlated with *F* (Spearman ρ = −0.733; Extended Data Fig. 1e). CKD prevalence did not differ by sequencing platform (Extended Data Fig. 1f), and four genetic subgroups differed in mean *F* (0.022 to 0.078) and CKD prevalence (3.6% to 6.4%; Extended Data Fig. 1g).

### Association analyses identify 1,114 qualifying variants across 365 nephropathy genes

We performed case-control analyses of the 7,665 functionally supported variants (Methods) among 13,434 rare coding and splice-region variants (minor allele frequency < 1%, minor allele count ≥ 3) within 606 of the 625 nephropathy-associated genes, identifying 1,114 qualifying variants (QVs) across 365 genes (Fig. 1b; Supplementary Table 2). From these, 265 QVs across 166 genes were associated with CKD at the variant level (Fisher exact *P* < 0.05, odds ratio (OR) > 1, 95% CI lower bound > 1; Tier A), 100 more than the 165 expected by chance; 107 (40.4%) were ClinVar P/LP and 63 (23.8%) were absent from ClinVar and gnomAD. Although the remaining 849 QVs (Tier B) did not reach variant-level significance, they carried strong functional priors (98% protein-altering; 28% ClinVar P/LP; criteria in Methods) and require independent replication. Only three variants passed variant-level false discovery rate (FDR) correction, in *COL4A3*, *GRHPR* and *HBB*. The subsequent analyses focus on Tier A QVs and the genes that harbour them, unless otherwise stated.

In gene-level tests that account for relatedness and group variants by annotation rather than case enrichment, 16 panel genes reached FDR *q* < 0.05, 10 of them Bonferroni-significant, including 13 and 8 of the 166 genes harbouring a Tier A QV (Fig. 2a; Supplementary Table 3). Six of the ten Bonferroni-significant genes kept significance when each extended family was left out in turn (*COL4A3*, *CLDN16*, *NPHS2*, *PKHD1*, *HBB* and *CTNS*; hereafter the supported genes). The strongest gene-level signals were *COL4A3* (*P* = 5.2 × 10⁻⁹), *NPHS2* (*P* = 5.9 × 10⁻⁹) and *PKHD1* (*P* = 6.5 × 10⁻⁹), all under the recessive model.

**Fig. 2:**
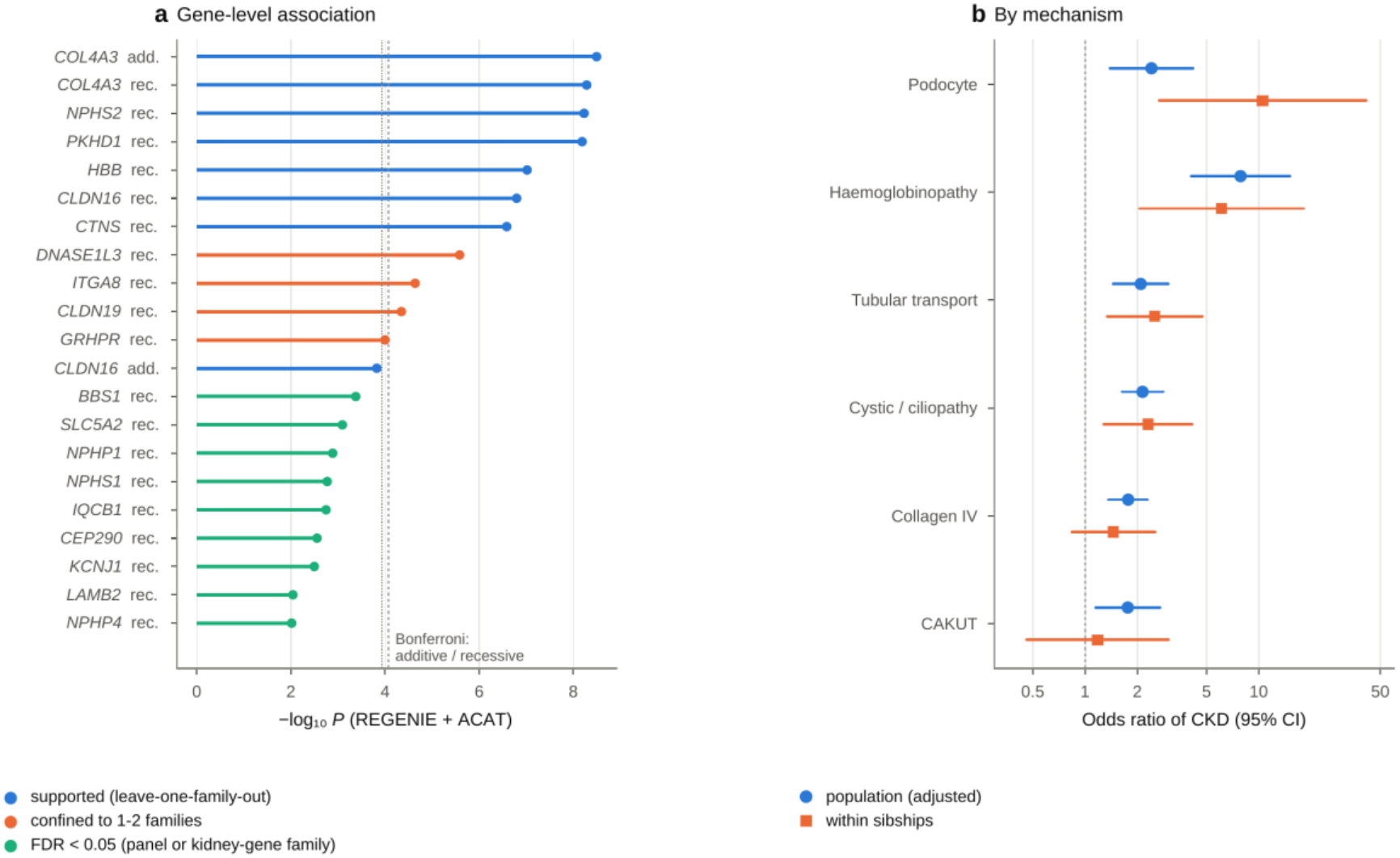
Gene-level associations and mechanism groups. **a**, Gene-level *P* values (REGENIE, aggregated Cauchy association test) under additive and recessive models; colour marks supported genes (significant when each extended family is left out in turn), genes carried by one or two extended families, and other genes at FDR *q* < 0.05 across the panel or within the pre-specified kidney-primary family (CSPP1, significant across the panel but not kidney-primary, is listed in Supplementary Table 3); dashed and dotted lines, Bonferroni thresholds for the additive and recessive models; add., additive; rec., recessive. **b**, Odds ratios by mechanism group in the population (adjusted for age, sex, ten principal components, three-generation family membership, *F* and a compatible genotype in any other panel gene; standard errors clustered on extended family) and within sibships (Mantel-Haenszel).

Genes harbouring Tier A QVs mapped to six therapeutically relevant disease groups, confirmed by group-level tests in pre-specified kidney-primary genes (Methods; five at Bonferroni significance and CAKUT at *P* = 0.009), each group carrying CKD risk independently of other panel genotypes (ORs 1.76-7.85; Fig. 2b; Supplementary Table 4): (i) glomerular basement membrane integrity (*COL4A3*, *COL4A4*, *COL4A5*); (ii) ciliopathy and cystic disease (*PKD1*, *PKHD1*, *CEP290*, *TMEM67*, *DYNC2H1*, *ALMS1*); (iii) renal tubular transport (*CTNS*, *SLC12A3*, *CLDN16*); (iv) podocyte (*NPHS1*, *NPHS2*); (v) congenital anomalies of the kidney and urinary tract (CAKUT; *PAX2*); and (vi) haemoglobinopathy (*HBB*). Each group except CAKUT has a gene-specific therapy or management change (pathway 2). Within sibships the podocyte, cystic, tubular and haemoglobin groups replicated (ORs 2.30-10.52) but collagen IV and CAKUT did not (Supplementary Note 1).

### Prevalence of QVs in the Emirati and global populations

Among the 198,862 individuals, 55,982 (28.2%) carried at least one QV, and more than one in six carriers had QVs in more than one gene (10,196; 18.2%). Carrying P/LP or loss-of-function (LoF) variants in two or more genes did not add risk beyond the per-gene trend (within-sibship OR 1.12, 0.89-1.41; Supplementary Table 4b).

The homozygous burden was substantially elevated. The 920 autosomal QV single-nucleotide variants (SNVs) had 866 homozygotes against 51 expected under Hardy-Weinberg equilibrium (17-fold; 95% CI 15.9-18.2). This excess was no greater than inbreeding predicts (Supplementary Note 2; indel homozygote calls were unreliable, Supplementary Fig. 1a). Homozygosity rose steadily with inbreeding, from 0.07% of the least inbred to 2.50% of those with *F* of 0.25 or more (Fig. 3a), and most homozygous calls lay within runs of homozygosity (Supplementary Fig. 1b). Likewise, parent pairs in trios sharing a P/LP or LoF variant in the same recessive gene rose from 0.6% to 3.7% (Fig. 3b).

**Fig. 3:**
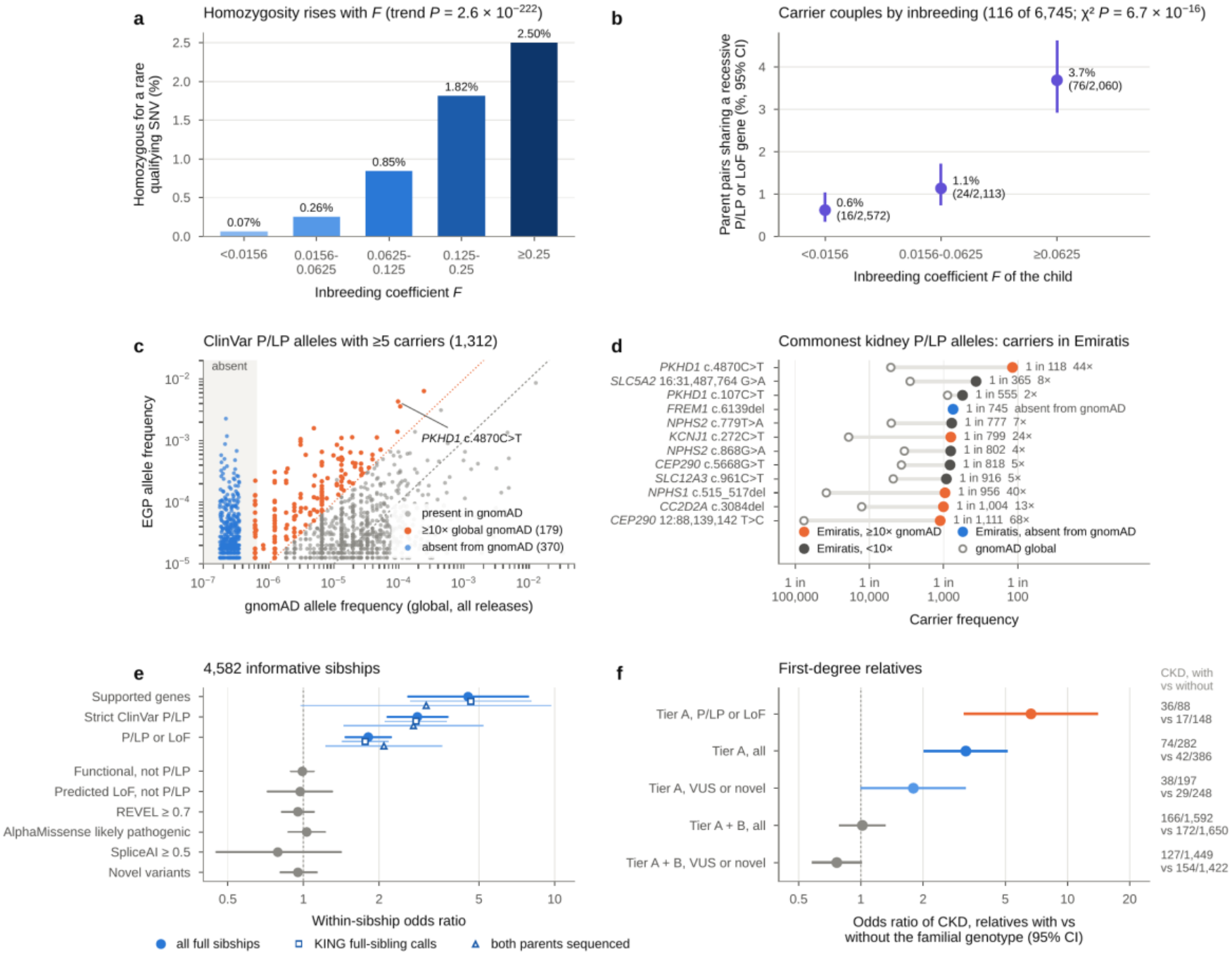
Consanguinity, a population-specific variant spectrum and within-family replication. **a**, Percentage of people homozygous for a rare qualifying single-nucleotide variant by inbreeding coefficient *F* (SNVs only; Cochran-Armitage trend *P* = 2.6 × 10⁻²²²). **b**, Percentage of parent pairs in trios who share a P/LP or high-confidence LoF variant in the same recessive gene, by the inbreeding coefficient of the child (Wilson 95% CI; χ² *P* = 6.7 × 10⁻¹⁶). **c**, Allele frequency in the EGP against the highest global allele frequency in gnomAD (v2.1.1 exomes, v3.1.2 genomes, v4.1) for 1,312 ClinVar P/LP alleles carried by at least five Emiratis; alleles absent from every gnomAD release are shown at left (blue, 370), and alleles at least tenfold more frequent than in gnomAD in orange (179); dashed line, equal frequency; dotted line, tenfold. **d**, Carrier frequency in Emiratis (filled) and in gnomAD (open; twice the global allele frequency) for the 12 ClinVar P/LP alleles in kidney-disease mechanism genes with the most carriers, *HBB* excluded; fold difference at right; orange, at least tenfold more frequent in Emiratis; dark grey, less than tenfold; blue, absent from gnomAD. **e**, Within-sibship odds ratios (conditional logistic regression, 95% CI) in 4,582 informative sibships for supported-gene, strict P/LP and P/LP or LoF genotypes and for variant classes without pathogenic evidence; open markers, sibships confirmed by KING full-sibling calls and sibships whose parents were both sequenced. **f**, Odds ratio of CKD (adjusted for age and sex; 95% CI) in first-degree relatives who share the index case’s genotype against relatives who do not, by evidence category, with the number of relatives with CKD among those with and without the genotype; Tier variants were selected in-sample, and Tier A or B variants without pathogenic evidence serve as a contrast.

QVs were strongly underrepresented in global reference resources: 961 of 1,114 (86.3%) were absent from gnomAD Middle Eastern samples. The distribution of pathogenic alleles was consistent with purifying selection: P/LP SNVs had 31% fewer homozygotes than non-damaging SNVs of the same frequency (Supplementary Fig. 1c). We identified 264 QVs (23.7%) absent from ClinVar and every gnomAD release; as a class, these novel variants added only a small excess of Tier A selections beyond chance and none within sibships (Supplementary Note 3). Founder alleles were common: of 1,312 P/LP alleles carried by at least five Emiratis, 370 were absent from gnomAD and 179 were at least tenfold more frequent than in gnomAD (Fig. 3c). Notable examples include *PKHD1* c.4870C>T, carried by 1 in 118 Emiratis (44 times its gnomAD frequency), 31 of them homozygous (Fig. 3d). Few of these alleles are recorded in neighbouring populations: only 9 of the 1,114 QVs were among pathogenic kidney-gene variants in 6,045 Qatari genomes, none homozygous, and *PKHD1* c.4870C>T was absent [17] (Supplementary Note 2).

Family-based analyses provided internal support for the variant-CKD associations (Fig. 3e; Supplementary Table 4b). In 4,582 sibships with affected and unaffected siblings, a compatible genotype in the supported genes raised the odds of CKD 4.52-fold (95% CI 2.61-7.84) and a strict ClinVar P/LP genotype 2.84-fold (2.16-3.75), whereas variants without pathogenic evidence showed no excess. Likewise, first-degree relatives who shared a CKD case’s Tier A genotype had CKD more often than relatives who did not (adjusted OR 3.22, 2.04-5.07; Fig. 3f), most steeply for biallelic genotypes (OR 20.0 against 1.97 for dominant genotypes). By age 60, 62% of relatives with the familial genotype had CKD, against 34% of non-carrier relatives. There was no such gradient for Tier A or B variants without P/LP or LoF evidence (OR 0.76, 0.58-1.00).

### Diagnostic value of QVs in the Emirati population

We identified CKD-compatible genotypes from the mode of inheritance (MOI) of each gene: heterozygous or homozygous for genes with autosomal dominant (AD) or X-linked MOI, and homozygous or compound heterozygous for autosomal recessive (AR) genes (Methods). Among the 11,642 CKD cases, 403 (3.46%) carried a Tier A variant in a CKD-compatible genotype, against 1,534 (0.82%) of controls (adjusted OR 4.48, 95% CI 3.95-5.08; within sibships 3.66, 2.63-5.09; Fig. 4a). Of these 403 cases, 163 (1.40% of all cases) carried ClinVar P/LP or high-confidence LoF variants, whilst 243 (2.09%) carried only VUS or novel variants (3 had both). The OR was stable across eleven sensitivity analyses, including controls aged 60 or over (3.49-5.02; Extended Data Fig. 2), across genetic subgroups (Cochran’s Q *P* = 0.98) and by sex (interaction *P* = 0.77). Including Tier B variants raised the proportion with a compatible genotype to 14.45% of cases against 8.82% of controls, but this estimate is exploratory and contingent on Tier B validation.

**Fig. 4:**
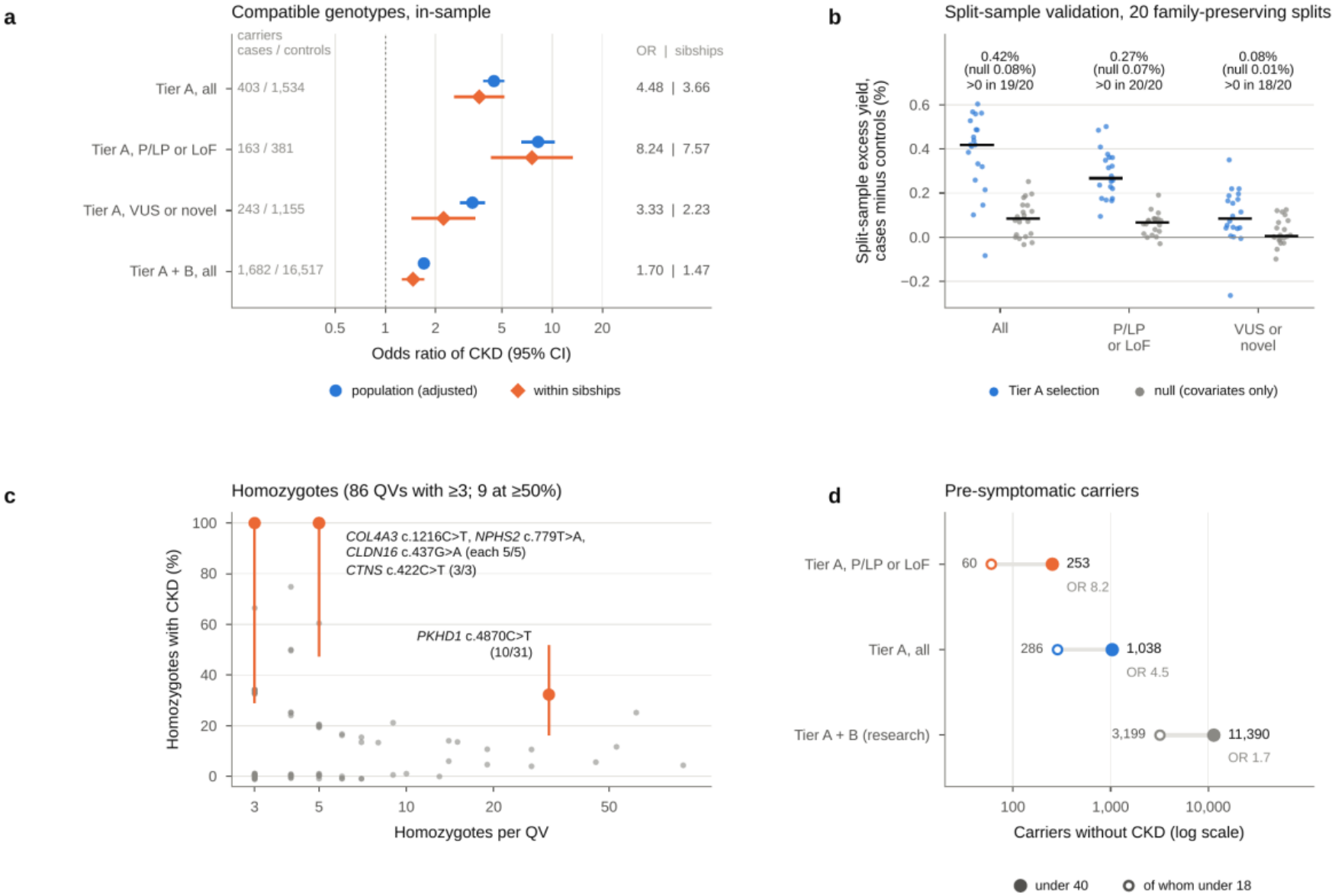
Risk carried by Tier A genotypes and pre-symptomatic carriers. **a**, Odds ratio of CKD (95% CI) for compatible Tier A genotypes in the whole cohort (circles; adjusted, Methods) and within sibships (diamonds), for all Tier A variants, those with a ClinVar P/LP or high-confidence LoF variant, the remaining variants of uncertain significance (VUS) or novel variants, and Tier A and B together; numbers are carriers among cases and controls. **b**, Split-sample excess yield for all Tier A, P/LP or LoF, and VUS or novel genotypes (percentage of cases minus percentage of controls with a compatible genotype) when Tier A variants were selected in one half of the cohort and measured in the other, across 20 splits that kept families together, for the observed phenotype (blue) and for a phenotype simulated from covariates alone (grey); black bars, medians. **c**, Percentage of homozygotes with CKD for each QV with at least three homozygotes (86 QVs); orange, the four variants for which every homozygote had CKD and *PKHD1* c.4870C>T (exact 95% CI); empirical-Bayes estimates, which allow for selecting the highest of 86, were 72% for 5 of 5 and 61% for 3 of 3 (prior mean 14%). **d**, People under 40 without CKD (*n* = 126,880) who carry a compatible genotype, by evidence category (filled, all; open, under 18), with population odds ratios of CKD; Tier A and B together is a research category.

These in-sample estimates are inflated because the variants were selected in the same cases. Selecting Tier A variants in one half of the cohort and measuring yield in the other, across 20 splits that kept families together (Methods), compatible genotypes were found in 1.15% of cases and 0.74% of controls, a median split-sample excess of 0.42% (positive in 19 of 20 splits; 0.08% when case status was simulated without genetic effects; Fig. 4b; Supplementary Table 5). In split-sample validation, only P/LP or LoF genotypes kept a clear excess, all of it from ClinVar P/LP variants, whereas the excess for VUS or novel variants was small.

Among cases, carriers of a supported-gene genotype developed CKD younger than other cases (median age at onset 31 against 51 years; Supplementary Table 6; *P* = 1.4 × 10⁻⁹). Despite the marked excess of homozygotes, most homozygous QVs had low observed penetrance (Fig. 4c): of 86 QVs with three or more homozygous carriers, fewer than one in ten homozygotes had CKD for 45, likely reflecting benign variation, incomplete penetrance and the young age of the cohort. However, at least half of homozygotes had CKD for 9, including *GRHPR* c.783del (3 of 4). Four established pathogenic variants in autosomal recessive genes showed CKD in every homozygous carrier identified (5 of 5, 5 of 5, 5 of 5 and 3 of 3; 95% CI 47.8-100% for five carriers and 29.2-100% for three): *COL4A3* c.1216C>T (p.Arg406Ter; autosomal recessive Alport syndrome), *NPHS2* c.779T>A (p.Val260Glu; steroid-resistant nephrotic syndrome) [18], *CLDN16* c.437G>A (p.Arg146His; familial hypomagnesaemia with hypercalciuria and nephrocalcinosis) [19] and *CTNS* c.422C>T (p.Ser141Phe; nephropathic cystinosis) [20]. None of the four is among the founder variants of a Saudi clinical exome cohort [21]. By contrast, only 10 of 31 homozygotes for the *PKHD1* founder allele had CKD. Supported-gene genotypes were five times more common in cases on kidney replacement therapy (KRT; 2.80% against 0.57%; OR 5.00, *P* = 4 × 10⁻¹¹), and collagen IV carriers were more often identified by albuminuria alone than by reduced eGFR alone (52% against 41%; OR 2.13, 95% CI 1.22-3.73).

### 253 pre-symptomatic individuals for surveillance

Of the 16,517 controls with a CKD-compatible genotype, 11,390 were under 40 years of age (Fig. 4d). Of these, 1,038 carried Tier A variants. Applying established clinical criteria (a compatible Tier A genotype that includes a ClinVar P/LP variant, or a high-confidence LoF variant in a gene where loss of function causes disease), 253 form the pre-symptomatic cohort for surveillance. In 32 of the 253 the qualifying variant is a LoF variant not classified P/LP, which needs confirmation first because this class did not replicate in split-sample validation (Fig. 4b); the other 785 Tier A carriers had only VUS or novel variants and are candidates for reclassification (pathway 1). A further 10,352 carried only Tier B candidate variants. Until Tier B variants are validated, these carriers are a research cohort, not candidates for return of results or surveillance.

An additional 7,081 young controls in families of a CKD case carry the familial variant as recessive heterozygotes; they are not at personal disease risk but are relevant for genetic counselling and reproductive planning. Of the 1,038 young Tier A carriers, 286 are under 18 (60 of the 253), making paediatric inherited nephropathy a priority target for the KGS programme.

As an independent check defined without case enrichment, we examined the 133 young controls with a clinical-grade genotype (a two-star ClinVar P/LP variant in a kidney-primary gene, in a compatible genotype, not counting heterozygotes in Alport and polycystic kidney disease spectrum genes; 51 of them among the 253). Reduced eGFR (60-89 ml/min/1.73 m²; 15.8% against 9.5%; adjusted OR 1.89, 95% CI 1.16-3.08) and kidney indication codes (Supplementary Table 7; 11.3% against 5.9%; 2.16, 1.25-3.73) were more common than in other young controls, and both persisted after excluding those with a first-degree relative with CKD and adjusting for healthcare use. From the cumulative incidence in clinical-grade carriers (58% by age 40 and 74% by 60, against 8% and 25% without a reportable genotype; Methods), about 30 of the 133 would develop CKD by 40 and 70 by 60. Albuminuria testing was rare: only 14% of the 253 had ever had UACR measured, and of 137 young controls with a clinical-grade collagen IV variant, heterozygotes included, none had albuminuria on record but 121 had never been tested, so their eligibility for early renin-angiotensin blockade is unknown rather than absent.

The interval between carriers’ current age and the median age at onset in carrier cases was gene-specific (cross-sectional estimate; prospective validation required; Extended Data Fig. 3): about 23 years for *COL4A3*, sufficient for monitoring and pre-emptive treatment, but none for sickle cell disease. Carrier couples sharing a Tier A variant in a recessive gene face a 25% recurrence risk per pregnancy; identifying them through cascade and premarital screening allows preimplantation genetic testing.

### A clinical framework for population-scale kidney genetic screening

The population-specific variant catalogue and pre-symptomatic carrier stratification reported here support a five-pathway clinical framework, operational within the existing EGP infrastructure and the KGS programme (Fig. 1c).

Pathway 1 - confirmatory molecular diagnosis in CKD cases: 403 cases (3.5%) carry a Tier A CKD-compatible genotype. Yield rose with the KGS referral criteria, mapped to health-record codes (Fig. 5a; Supplementary Table 7b): it was highest with a specific tubulopathy code (10.9%), a family-history code (10.6%) or kidney transplantation (9.3%), and in split-sample validation, yield in cases with any of these three was 2.4%, against 1.2% in all cases and 0.7% in controls. Diabetes and hypertension did not distinguish genetic CKD (Fig. 5b): diabetes or hypertension was confirmed at or before CKD onset in 73.9% of cases, as in 71% of cases with a Tier A genotype, and the Tier A OR was 4.62 without diabetes or hypertension and 4.40 with them (Fig. 5c). For cases without a Tier A diagnosis, stored EGP WGS data are eligible for reanalysis as the gene-disease catalogue expands. We scored each QV under a population-level adaptation of the ACMG/AMP points framework [22,23], counting only evidence independent of tier selection (Methods): 32 QVs in 30 genes had at least two such lines and none against (25 in Tier A, 7 in Tier B; Extended Data Fig. 4a-c; Supplementary Table 2), 22 of them already ClinVar P/LP, an immediate reclassification set for patients with uninformative VUS reports. Five LoF alleles in kidney genes not classified as P/LP reached a proposed pathogenic or likely pathogenic classification, four of them absent from ClinVar and gnomAD; we will submit them to ClinVar (Supplementary Table 8).

**Fig. 5:**
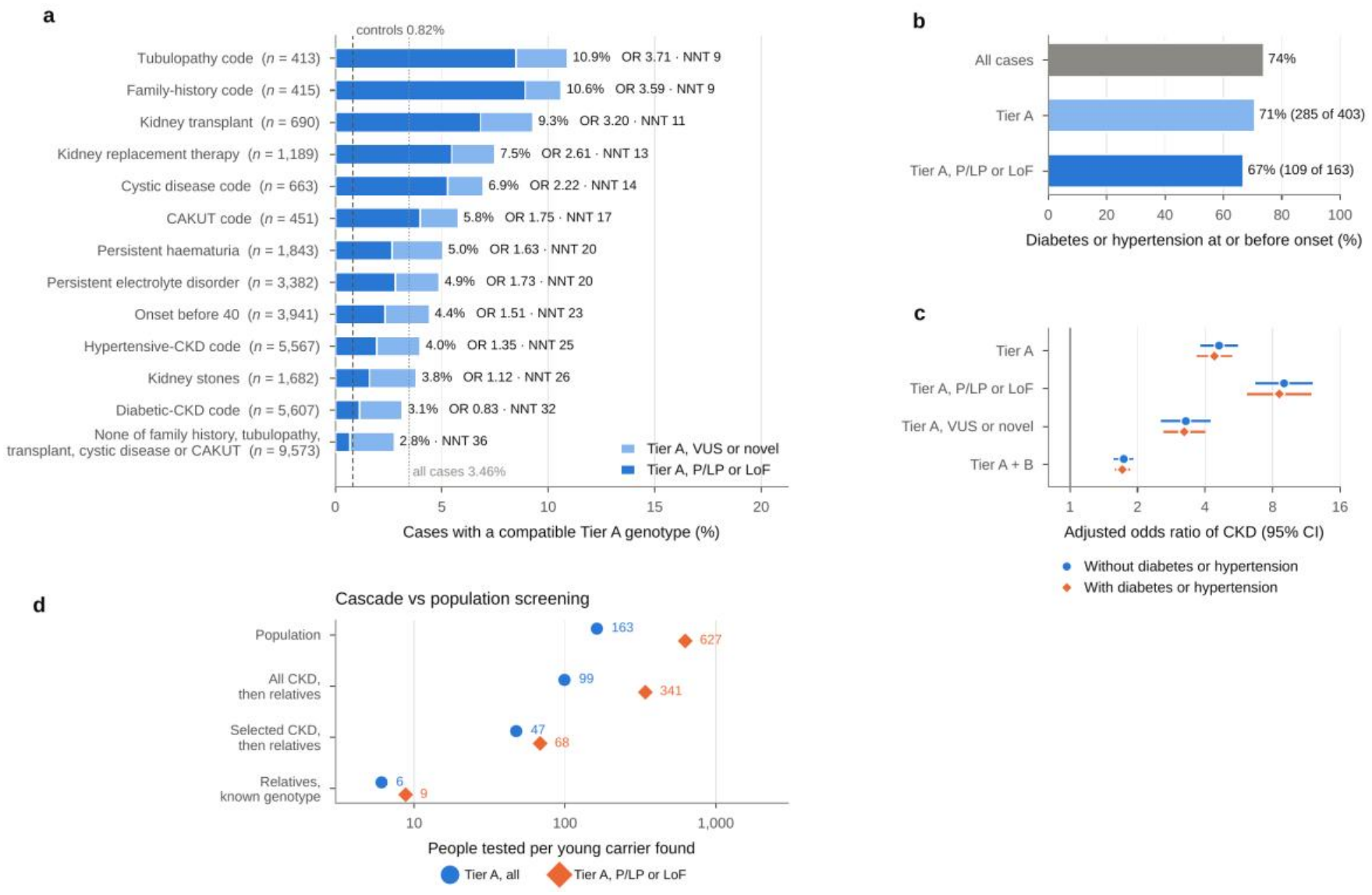
Selecting patients for genetic testing. **a**, Yield of compatible Tier A genotypes among cases by clinical indication (dark, with a P/LP or LoF variant; light, with VUS or novel variants only), with odds ratio against other cases and the number needed to test (NNT; people tested per genotype found); dashed line, control background (0.82%); dotted line, all cases (3.46%); complement codes (24 cases, no finding) are not shown. **b**, Share of all cases, cases with a Tier A genotype and cases with a P/LP or LoF genotype with diabetes or hypertension recorded at or before CKD onset (within 90 days). **c**, Adjusted odds ratios of CKD (95% CI) for Tier A, P/LP or LoF, VUS or novel and Tier A + B genotypes, in cases without and with diabetes or hypertension against all controls. **d**, People tested per young carrier found under four strategies: population screening; testing all patients with CKD, then their first-degree relatives; testing patients with a family-history code, a tubulopathy or a transplant, then their relatives; and testing first-degree relatives of index cases whose genotype is already known from EGP sequencing; shown for all Tier A genotypes (circles) and for those with a P/LP or LoF variant (diamonds).

Pathway 2 - gene-specific disease management: each mechanism group (Fig. 2b) has treatment implications. In collagen IV genes (*COL4A3*, *COL4A4*, *COL4A5*), early renin-angiotensin blockade delays kidney failure in Alport syndrome [24] and avoids unnecessary biopsy; in cystic genes (*PKD1*, *PKD2*, *PKHD1*), tolvaptan eligibility [25], recurrence-risk counselling and living-donor exclusion depend on molecular confirmation; in tubular and metabolic genes (*CTNS*, *CLDN16*, *GRHPR*), cysteamine [20], electrolyte replacement and the choice of combined liver-kidney transplantation are genotype-driven; in genetic steroid-resistant nephrotic syndrome (*NPHS2*, *INF2*), immunosuppression is ineffective and should be avoided [26]; and sickle cell nephropathy (*HBB*) calls for haematology co-management.

Pathway 3 - cascade genetic testing: a confirmed molecular diagnosis triggers family cascade testing, led by the Genetic Medicine Specialist. In families of a CKD case, 7,321 young controls share an affected relative’s compatible genotype (Tier A or B) and are the primary target, given the excess risk in relatives who share the index genotype (Fig. 3f). Where the index genotype was already known from EGP sequencing, testing first-degree relatives needed 9 tests per young carrier of a P/LP or LoF genotype, against 627 for population screening (72-fold fewer, 95% CI 48-99; Fig. 5d; Supplementary Table 9a-d). Cascade testing identifies at-risk relatives before symptom onset, enables safe living-donor evaluation (variant carriers are excluded from donation) and supports reproductive planning, including preimplantation genetic testing for the four recessive variants with CKD in every homozygous carrier.

Pathway 4 - pre-symptomatic surveillance of Tier A carriers: the 253 young carriers of P/LP or LoF Tier A genotypes represent the surveillance cohort for gene-specific prevention, with gene-specific intervals of up to about 23 years between carrier age and onset (*COL4A3*; cross-sectional estimate; Extended Data Fig. 3) providing lead time for monitoring and pre-emptive treatment. Relatives found homozygous for these four variants warrant earliest attention, given the established efficacy of early renin-angiotensin blockade in autosomal recessive Alport syndrome and of cysteamine in cystinosis [20,24]. Pathway 5 - integration into the UAE Premarital Screening programme: of 124 recessive genes with a Tier A QV, 51 are on the UAE premarital screening (PMS) panel of 573 genes [2]. The 73 genes outside it, among them *CLDN16* and *CLDN19*, held 34 of 100 biallelic Tier A genotypes in cases (Supplementary Table 9e). Nephropathy genes outside the PMS panel are candidates for inclusion, and for genes on it Emirati variant-level evidence can improve identification of carrier couples.

## Discussion

A prerequisite for clinical implementation of the KGS programme has been a population-specific variant catalogue calibrated to the Emirati population. Arab ancestry remains underrepresented in gnomAD, ClinVar and All of Us, so variant interpretation in Emirati patients has relied on frequency and pathogenicity data from predominantly European-ancestry populations with distinct allele spectra. The 1,114 qualifying variants across 365 nephropathy genes characterised here, of which 264 are absent from ClinVar and every gnomAD release and 86% from gnomAD Middle Eastern samples (Supplementary Table 2), provide the Emirati-calibrated evidence base required for clinically meaningful variant interpretation. For known variants, Emirati allele frequencies and odds ratios enable context-specific classification; for novel variants, this catalogue is the primary evidence for KGS variant interpretation, cascade testing and surveillance eligibility.

Beyond variant discovery, the findings reported here support a five-pathway genomics-driven clinical framework aimed at improving CKD management and prevention across the UAE healthcare system. Compatible Tier A genotypes were found in 3.5% of unselected cases (1.4% with P/LP or LoF variants, the class that replicated in split-sample validation), below the 9-17% reported in clinically referred cohorts [8,9], and in about one in ten with a family history, a tubulopathy or a transplant (Fig. 5a), the indications proposed by KDIGO [26], whether or not they had diabetes or hypertension. Consanguinity made biallelic genotypes common [27], and in relatives they carried far higher odds of CKD than dominant genotypes (OR 20.0 against 1.97), whose modest effect resembles that in outbred biobanks [28,29].

Applying KDIGO eGFR and albuminuria criteria to ten years of EHR data across the Abu Dhabi health system identified 11,642 CKD cases; ICD diagnostic codes alone captured only 55.0% of these, and a filtration-only approach based on eGFR would have missed the 40.7% of cases ascertained through albuminuria alone. Genomic studies relying on administrative coding therefore risk systematic underascertainment of the proteinuric disease spectrum.

Of the 1,038 people under 40 without CKD who carry Tier A genotypes, 286 are under 18 (60 of the 253 with P/LP or LoF variants), raising specific clinical and ethical considerations for this subgroup. For conditions where early intervention is both available and time-sensitive, return of results to minors is clinically warranted: nephropathic cystinosis, where cysteamine therapy initiated before irreversible kidney damage substantially improves outcomes, and autosomal recessive Alport syndrome, where renin-angiotensin blockade initiated before proteinuria onset delays kidney failure. For conditions with typical adult onset, such as *PKD1*-related autosomal dominant polycystic kidney disease presenting in the fourth decade, the potential benefit of early surveillance must be weighed against the child’s future right to autonomous decision-making. The KGS programme is establishing an ethics advisory committee to develop return-of-results protocols for minors, including provisions for adolescent assent and genetic counselling support.

This study has limitations. About three in five Tier A selections are expected by chance in this consanguineous population, so only within-family and split-sample designs separate real effects from structure, and split-sample analyses cannot test variants confined to one family. Penetrance estimates for the four variants with CKD in every homozygous carrier rest on three to five carriers each; lower 95% confidence bounds of 29-48% are consistent with high penetrance but do not establish it, and these findings should be regarded as hypothesis-generating until more homozygous carriers are identified. Tier B variants lack variant-level statistical support and require independent replication before clinical use. Variants were not confirmed orthogonally, although Mendelian checks in 12,660 trios, platform consistency and within-family segregation reduce this risk. Short reads made indel homozygote calls unreliable and *PKD1* exons 1-33 ambiguous, structural variants were not analysed, and compound heterozygotes were unphased. All findings derive from a single Emirati founder population; effect sizes and variant frequencies may differ in outbred Arab populations, and no Arab cohort of comparable size is yet available for replication.

In summary, this study characterises the rare variant architecture of CKD in an Arab population at population scale. Using the consanguinity structure of the Emirati founder population and deep EHR-linked phenotyping through PhenoEGP, we provide a population-specific variant catalogue to inform the KGS programme and outline a genomics-driven clinical framework spanning diagnosis, treatment, prevention and reproductive planning. The methodological approach demonstrated here, combining population-scale WGS with longitudinal clinical data and within-family and split-sample tests in a consanguineous founder population, provides a template for rare variant discovery in similar programmes globally.

## Supporting information

Ext Fig 4

Ext Fig 1

Ext Fig 2

Ext Fig 3

## Data Availability

All data produced in the present study are available online at https://doi.org/10.5281/zenodo.24335102 (analysis code, aggregate data and Source Data for every figure) or are contained in the manuscript and its Supplementary Information. Individual-level whole-genome sequence and health-record data from the Emirati Genome Program cannot be shared publicly under UAE data-protection law. They are available to researchers through an application to the Abu Dhabi Department of Health, subject to Research Ethics Committee approval; requests should be directed to Javier Quilez.

## Methods

### Study population and EHR linkage

Participants were UAE nationals enrolled in the Emirati Genome Program (EGP) with whole-genome sequencing and linked electronic health records in PhenoEGP, an Observational Medical Outcomes Partnership (OMOP) common data model of Abu Dhabi health-system records. Recruitment to the EGP began in 2019 and is ongoing; this analysis uses data freeze version 1. The study was approved by the Abu Dhabi Department of Health Research Ethics Committee (EGP-2019-001) and the Abu Dhabi Health Research and Technology Ethics Committee (DOH/ADHRTC/2026/407). All participants gave written informed consent for whole-genome sequencing and linkage to their health records. The study followed the Declaration of Helsinki. Individual-level data were analysed within the EGP secure environment; only aggregate results left it. Individual results were not returned within this research study; return to participants and families is through the KGS programme, with its own consent and confirmatory testing.

### KDIGO eGFR and albuminuria criteria and CKD case definition

Cases met KDIGO chronicity criteria [16] on either axis in records from 2014 to 2024. On the filtration axis, cases had eGFR below 60 ml/min/1.73 m² (G3a-G5) on at least two distinct dates at least 90 days apart. On the albuminuria axis, cases had UACR of 3 mg/mmol or more (A2-A3) on at least two dates at least 90 days apart. eGFR was the laboratory-reported value where available, otherwise the race-free CKD-EPI 2021 creatinine equation [30], with the CKD-EPI 2012 cystatin C equation [31] as fallback. Because these equations are not validated in children, the main estimates were repeated without the 737 cases (6.3%) defined only by eGFR before age 18, 161 of them in the first year of life (Extended Data Fig. 2); about half of these had a latest eGFR back in the normal range, and few (about 6%) had a CKD diagnosis code. The axis date was the first confirmatory measurement, and laboratory onset was the earlier of the two axis dates. A further 173 analysed cases without laboratory criteria were included on a record of dialysis, kidney transplantation or kidney failure. Controls had at least one eGFR or UACR measurement, no eGFR below 60 ml/min/1.73 m² or UACR of 3 mg/mmol or more at any time, and no CKD, kidney failure, dialysis, transplant or acute kidney injury (AKI) record. Of 504,047 genomes in the version 1 EGP data freeze, 449,982 had linked clinical records. Of these, 11,867 met the case definition and 190,381 the control definition (one control was later removed during phenotype cleaning, leaving 202,247 eligible participants). A further 50,911 met neither and were not analysed: 25,967 had an unconfirmed abnormal result, 18,521 an AKI record only and 6,423 a CKD or kidney failure International Classification of Diseases (ICD) code without laboratory evidence. The remaining 196,823 had no kidney-function test on record. Laboratory verification used the latest eGFR and UACR stage on record. Onset was the earliest of the first laboratory evidence of CKD and the first CKD diagnosis code.

Indications and comorbidities were taken from condition records using source ICD-9 and ICD-10 codes and their descriptions; OMOP concept mappings were not used because they are incomplete in this database. Diabetes and hypertension were confirmed by at least two records at least 30 days apart and counted as pre-existing if first recorded no later than 90 days after CKD onset. Indications followed the KGS referral criteria: family-history codes, specific tubulopathy codes, kidney transplantation, kidney replacement therapy, congenital anomalies of the kidney and urinary tract (CAKUT), cystic kidney disease, persistent haematuria (at least two records 90 days or more apart, or a persistent-haematuria code) or electrolyte disorder (at least two records 90 days or more apart), kidney stones (at least two records 180 days or more apart), complement-mediated disease codes, and onset before 40 years. Hypertensive and diabetic CKD codes were analysed alongside them as comparison categories (code lists in Supplementary Table 10).

### Whole-genome sequencing and quality control

DNA was extracted from whole blood, and genomes were sequenced on MGI, Illumina or Oxford Nanopore platforms to a depth of about 30×, aligned to GRCh38 and called with default variant-filtering settings. CKD prevalence did not differ by platform (χ² *P* = 0.12; Extended Data Fig. 1f), although Illumina genomes had slightly higher adjusted odds of CKD than MGI genomes (OR 1.08, 95% CI 1.04-1.13) and one sequencing batch of 577 Illumina genomes had a prevalence of 14.6%; excluding it left the Tier A odds ratio unchanged (4.49 versus 4.48). Tier A odds ratios did not differ between platforms (Cochran’s Q *P* = 0.27 for any Tier A genotype and 0.13 for actionable genotypes; Supplementary Table 11). Genotypes for the 606 panel genes available in the data freeze (of 625 in the KGS panel) were extracted from the data freeze in two separate runs (passes) and analysed for participants screened in both, so that no unscreened person was coded as a non-carrier; 2,749 of the 202,247 eligible participants lacked one pass and were excluded.

Sample quality control removed 636 samples: one of each duplicate pair, and all members of clusters with more than two near-identical genomes. Variant quality control removed variants with an alternate allele frequency of 1% or more (5% or more for strict ClinVar P/LP alleles, so that recessive founder alleles above 1% were not discarded; this retained one variant, which met neither tier), a minor allele count below 3, implausible homozygote counts, or complex indel sites, together with five artefact-prone genes (*FANCI*, *FGFR3*, *KCTD1*, *MAFB*, *SNRPB*) and *CYP21A2*, eight variants judged artefacts on manual review (six recurrent single-base insertions and two SNVs), and 79 single-base indels observed only in Oxford Nanopore genomes (homopolymer errors). An overlay then flagged the following variants (H1-H4 among P/LP and LoF variants), which were excluded from the tiers and from all genotype analyses:

- **H1:** variants in dominant genes with two or more homozygotes.
- **H2:** variants in X-linked genes with two or more female homozygotes.
- **H3:** heterozygote excess suggesting mis-mapping (frequency 0.5% or more and fewer than 0.2 times the inbreeding-expected homozygotes).
- **H4:** variants in recessive or unclassified genes with five or more homozygotes and no case enrichment among them.
- **H5:** Mendelian failure in trios (more than 10% Mendelian errors with five or more informative trios, or transmission below 30% with ten or more transmissions and *P* < 0.001), or platform-specific frequency (*q* < 10⁻⁶ and a fivefold or larger carrier-frequency range across sequencing platforms).

Trios (12,660) and sibships came from the EGP family reconstruction (Supplementary Table 12).

### Population structure and consanguinity

Population analyses used logistic regression adjusted for age, sex, the first ten principal components, membership of a three-generation family in the EGP family reconstruction and the inbreeding coefficient *F*, the components computed with PLINK 2.0 (--pca approx) on the Emirati genomes merged with 1000 Genomes Project samples [32], and *F* with PLINK 1.9 (--het) on variants at Global Screening Array positions extracted from the genomes of the data freeze. Genetic subgroups were defined by *k*-means clustering (*k* = 4; *k*-means++ initialisation, best of five starts) of the first four principal components after standardisation, and numbered by mean PC1. Cases and controls, women and men, and the three sequencing platforms occupied the same regions of principal-component space (Extended Data Fig. 1a-c). The subgroups are clusters of genetic similarity used to check estimates across population structure; they are not ethnic, tribal or geographic categories. Tier A odds ratios were estimated within each subgroup with the same covariates and compared by Cochran’s Q, omitting subgroups with too few carriers for an estimate. Tier A odds ratios were also estimated separately in women and men, with a genotype-by-sex interaction term (Wald test); the 192 participants with no recorded sex were omitted from these models. Diabetes and hypertension were not included as covariates, because rare nephropathy variants can cause secondary hypertension and impaired glucose metabolism and adjusting for them could introduce collider bias; estimates were instead compared in cases with and without them (Fig. 5c) and in a case set without pre-existing diabetes or hypertension (Extended Data Fig. 2).

### Gene panel and variant annotation

Variants were annotated with Ensembl VEP 116 on MANE Select transcripts [33], with LoF confidence, REVEL, CADD, SpliceAI, AlphaMissense and gnomAD v2.1.1 exome, v3.1.2 genome and v4.1 joint frequencies [34], and with ClinVar [35] (July 2026 release). High-confidence LoF variants were stop-gained, frameshift, canonical splice-donor or splice-acceptor and start-lost variants on the MANE Select transcript, unless predicted to escape nonsense-mediated decay (VEP NMD plugin) or in a single-exon transcript (low-confidence LoF). Strict P/LP required a ClinVar pathogenic or likely pathogenic classification without conflicts; review stars were recorded. Actionable variants were strict P/LP variants or high-confidence LoF variants in genes where loss of function causes disease (genes with recessive, X-linked or unknown inheritance, and dominant genes with haploinsufficiency evidence, pHaplo ≥ 0.86 [36]). LoF alleles in *KCNJ5*, whose disease is caused by gain of function, and one homopolymer insertion in the *TNXB*-*TNXA* pseudogene region (c.6767dup) were not counted as actionable, nor was *COL4A5* c.231+2T>C, which was set aside pending read-level review of the call and confirmation of its effect on splicing because none of its six hemizygous carriers (all men) had a CKD or haematuria code, unexpected for X-linked Alport syndrome; it is a Tier B variant, so no Tier A estimate depends on it. Results and figures refer to actionable genotypes as P/LP or LoF. Mode of inheritance came from GenCC [37] with ten curated overrides (Supplementary Table 13). A compatible genotype was any carrier for dominant and X-linked genes and, for recessive genes, a homozygote or a carrier of two different qualifying alleles (unphased) (genes of unknown inheritance were coded as recessive; four Tier A actionable variants are in such genes); heterozygotes in genes with both dominant and recessive inheritance counted only where a dominant kidney phenotype is established (Alport syndrome and autosomal dominant polycystic kidney disease spectrum genes), and *HBB* counted only as sickle cell disease genotypes (HbSS, or HbS with a second pathogenic *HBB* allele). Pre-specified kidney-primary genes (127, of which 113 are on the panel) were assigned before analysis to nine mechanism groups: glomerular basement membrane (collagen IV), podocyte, ciliopathy and cystic disease, tubular transport, CAKUT, complement and thrombotic microangiopathy, metabolic and stone disease, autosomal dominant tubulointerstitial kidney disease, and haemoglobinopathy (Supplementary Table 13). For a sensitivity analysis, every panel gene was assigned one mechanism from the disorder listed for it by Groopman et al. [8]: the pre-specified assignment where one existed, otherwise fixed keyword rules applied in a set order of precedence, with nine manual assignments (Supplementary Table 13). Genes with a gene-specific therapy or management change were listed before analysis (Supplementary Table 14). A clinical-grade genotype was a compatible genotype that included a ClinVar P/LP variant with at least two review stars in a kidney-primary gene, not counting heterozygotes in Alport and polycystic kidney disease spectrum genes and excluding *RET*, *HNF4A* and *SLC5A2*; young controls with clinical-grade collagen IV variants were also counted with heterozygotes included.

### Two-tier qualifying variant classification

Variants with a minor allele count of at least three and functional support (strict P/LP, LoF, REVEL ≥0.7, CADD ≥25 or SpliceAI ≥0.5) were tested with an allele-based Fisher exact test (Haldane-Anscombe OR). Tier A required *P* < 0.05 and a lower 95% confidence bound of the OR above 1; Tier B required absence from gnomAD genomes or a frequency below 10⁻⁴, an OR above 1 and at least two case carriers, without meeting Tier A (Supplementary Note 3). The number of Tier A selections expected by chance in the full variant pool was computed exactly, for each variant, from the hypergeometric distribution of its case allele count given its minor allele count. A variant was called novel if it was absent from ClinVar and had no allele count in any gnomAD release or population (v2.1.1 exomes, v3.1.2 genomes and v4.1 joint). Because both tiers were selected in this cohort, split-sample estimates are reported beside in-sample ones, and ClinVar classification, predicted loss of function and mode of inheritance were used to characterise variants within the tiers.

### Gene-level burden testing

Gene-level tests used REGENIE v4.1 [38]. Step 1 fitted 45,856 linkage-disequilibrium-pruned common SNPs, which models relatedness and population structure by whole-genome regression. Step 2 tested four annotation masks (strict P/LP; plus high-confidence LoF; plus low-confidence LoF, splice variants with SpliceAI ≥ 0.5 and missense variants with REVEL ≥ 0.5 or CADD ≥ 25; plus all other missense and in-frame variants) at allele-frequency thresholds of 1% and 0.1%, under additive and recessive models (recessive masks built with REGENIE’s compound-heterozygote option, which codes two or more qualifying alleles in a gene, unphased, as biallelic), with Firth correction; masks were combined by the aggregated Cauchy association test [39]. Masks excluded the same quality-control failures as the variant tiers. Calibration was checked by genomic inflation (λ = 0.94 for the additive and 0.37 for the recessive model, deflated by sparse biallelic counts) and, for the recessive model, by five phenotypes simulated from covariates only. Significance used Bonferroni and FDR thresholds across all panel genes and, as a pre-specified secondary analysis, within the family of kidney-primary genes (127 listed in nine mechanism groups; 110 tested under the additive and 93 under the recessive model). FDR (q < 0.05) defined gene-level association; Bonferroni significance that held when each extended family was left out in turn defined the supported genes. Robustness was tested by leaving out one extended family (Leiden communities [40] of the relatedness graph) at a time.

Mechanism groups were tested as a compatible genotype (actionable variants) in any gene of the group against none, by logistic regression with the population covariates and standard errors clustered on extended family, adding an indicator for a compatible genotype in any other panel gene, and within sibships by the Mantel-Haenszel method. Models were refitted without the ten supported genes and genes confined to one or two families and without each gene in turn, and Bonferroni correction covered the six groups with enough carriers to be tested. Among cases, carrier cases were compared with other cases for kidney replacement therapy, latest eGFR category G4-G5, latest UACR category A3 and ascertainment by albuminuria alone rather than reduced eGFR alone, with additional adjustment for diabetes and hypertension, each confirmed by two or more records at least 30 days apart. Kidney testing was taken as any eGFR or UACR result on record.

### Hardy-Weinberg enrichment, split-sample validation and sensitivity analyses

The proportion of people homozygous for a qualifying SNV was compared across *F* strata (below 0.0156, 0.0156-0.0625, 0.0625-0.125, 0.125-0.25 and 0.25 or more) by Cochran-Armitage trend test. For each autosomal SNV with allele frequency *p* below 1%, the expected number of homozygotes was *Np*² under Hardy-Weinberg equilibrium and Σᵢ[*p*² + *F*ᵢ*p*(1 − *p*)] given each person’s inbreeding coefficient *F*ᵢ, with *p* estimated within genetic subgroup for the subgroup-adjusted expectation. Selection against homozygotes was tested by Poisson regression of the observed homozygote count of each variant on variant class, with the log *F*-adjusted expectation as offset and allele-count bins (3-4, 5-9, 10-19, 20-49, 50-99, 100-199, 200-499 and ≥500) as covariates, comparing strict P/LP, LoF and damaging missense SNVs with non-damaging or ClinVar benign SNVs (Supplementary Fig. 1c). Runs of homozygosity of at least 3 Mb were called with PLINK 1.9 (--homozyg; at least 25 SNPs, at most 250 kb per SNP, gaps of at most 2 Mb, at most one heterozygote per 25-SNP window) on the 45,856 linkage-disequilibrium-pruned common SNPs used for REGENIE step 1; *F*ROH was the summed run length divided by 2,875 Mb. A homozygous call was supported if it lay inside a run in the same person.

To calibrate case-enriched variant selection, we split families 50:50 twenty times, selected variants in one half with the Tier A criteria and measured them in the other (one-sided hypergeometric test), and repeated the procedure with a phenotype simulated from covariates only. Reported case and control yields and their excess are medians across the twenty splits, each split’s excess computed within that split. Because some young controls will develop CKD later, sensitivity analyses used alternative control sets (aged 40 or over, aged 60 or over, tested on both axes, or both) and case sets (eGFR axis, albuminuria only, a chronic laboratory axis, no pre-existing diabetes or hypertension, and excluding cases defined only by eGFR before age 18 or in the first year of life), and omitted *HBB* (Extended Data Fig. 2).

### Family co-segregation, founder variants and at-risk classification

Within-family analyses used full sibships (KING 2.2.7 [41] full-sibling relationships), validated nuclear families and extended families, with conditional logistic regression adjusted for age and sex and with Mantel-Haenszel odds ratios across sibships discordant for genotype. Oligogenic inheritance was tested within sibships by conditional logistic regression on the number of genes carrying a P/LP or LoF variant, with a term for two or more genes beyond the linear trend (Supplementary Table 4b). Trios were analysed with the transmission disequilibrium test and by counting homozygous children of two heterozygous parents, with children aged 40 or over without CKD as the comparison group (Supplementary Table 4b). Cascade analyses compared CKD in relatives of genetically diagnosed cases with and without the familial genotype, by logistic regression adjusted for age and sex, overall, by degree of relationship and by genotype class. Relatives under 40 without CKD who shared their family’s variant were counted within Leiden extended families in which a CKD case carried the same variant. Cascade yield was the number of relatives tested per relative under 40 without CKD found to carry the index case’s genotype, with one index case per family (earliest onset first; random and latest-onset choices as sensitivity analyses). It was compared with population screening of controls under 40 outside the cascade families, with bootstrap 95% confidence intervals over index families (1,000 replicates). End-to-end efficiency added the patients tested to find index cases, overall and for patients with a family-history code, a tubulopathy or a transplant, and was compared with testing only relatives of index cases whose genotype is already known from EGP sequencing.

The EGP allele frequency of each P/LP allele carried by at least five people was compared with the highest all-population frequency in gnomAD v2.1.1 exomes, v3.1.2 genomes and v4.1, and with the highest population-specific frequency; alleles with no allele count in any release were called absent. Concentration of P/LP alleles carried by at least five people in one genetic subgroup was tested by χ² across the four subgroups with Benjamini-Hochberg correction, and the number of extended families carrying each allele was counted (Supplementary Note 2). A parent pair in a trio was counted as sharing a recessive gene when both parents carried a P/LP or high-confidence LoF variant in the same recessive gene; the share was compared across strata of the child’s *F* by χ² test, with Wilson 95% confidence intervals. Recessive genes with a Tier A QV were compared with the gene list of the UAE premarital screening programme, counting biallelic Tier A genotypes in cases within and outside it. Panel efficiency was assessed in the same splits by ranking genes by excess cases with a compatible genotype in one half and measuring the share of the other half’s excess captured (Supplementary Note 2). QVs were matched on gene and coding change to the pathogenic and likely pathogenic kidney-gene variants reported in 6,045 Qatari genomes [17] and to the founder variants of a Saudi clinical exome cohort [21] (Supplementary Note 2).

Age at onset used the onset date defined above and was compared between groups by Mann-Whitney test; because records start in 2014, onset ages were also compared in incident cases with onset from 2015. In relatives of index cases, cumulative incidence used delayed entry at the start of records in 2014, because these families were ascertained through an affected member. The number of young controls with a clinical-grade genotype expected to develop CKD by ages 40 and 60 was estimated from delayed-entry cumulative incidence in all carriers of clinical-grade genotypes (cases with onset from 2015 counted as events, earlier cases not at risk), conditional on each person’s current age. The gene-specific interval to onset was the median age at onset among cases with a compatible genotype in that gene (a supported-gene genotype, or a ClinVar P/LP variant with at least two review stars in a kidney-primary gene; genes with at least three such cases with an onset age) minus the median age of genotype carriers under 40 without CKD. Early signs in controls under 40 (eGFR 60-89 against 90 ml/min/1.73 m² or more, among those with an eGFR stage; a UACR measurement on record; haematuria, hypertension and kidney indication codes) were compared between carriers and other young controls by logistic regression with the population covariates, and again after excluding people with a first-degree relative with CKD and after adjustment for healthcare use (log of one plus the number of record dates; Supplementary Table 7).

### Population evidence for variant classification

Population evidence for variant classification followed the ACMG/AMP points framework [22,23], with the strengths of PS4 and PM3 adapted for a consanguineous population cohort: PVS1 for canonical null variants (high-confidence LoF that is stop-gained, frameshift, start-lost or at the ±1 or 2 splice positions) in genes with an established LoF mechanism, at moderate strength if predicted to escape nonsense-mediated decay [42]; PS4 from case enrichment in dominant and X-linked genes (odds ratio ≥5 with the lower 95% confidence bound above 1; strong with FDR significance, moderate with split-sample replication); PM3 from homozygous cases in recessive genes, capped for consanguinity as recommended by ClinGen [43] (moderate only with at least two homozygous cases and more than expected from the case proportion, binomial *P* < 0.05; otherwise supporting); PP1 from a sibship LOD score (0.6, 1.2 and 1.8 for supporting, moderate and strong, summed across sibships; the supporting threshold is that proposed for evidence from more than one family and was applied also to single sibships [44]); PM2 (supporting) for absence from gnomAD with an allele frequency below 10⁻⁴ (dominant) or 10⁻³ (recessive) in EGP controls; PP3 (supporting, applied once and not with PVS1) from REVEL ≥0.644 for missense variants [45] or SpliceAI ≥0.2 [46]; and age-aware BS2 from unaffected homozygotes aged 40 or over in recessive genes (supporting with at least three and an upper 95% confidence bound of penetrance below 50%; strong with at least ten and below 20%). PS4 and PM3 were never applied to the same gene, so no case was counted twice, and case-level criteria used CKD rather than the gene-specific disorder as the phenotype, a population-level adaptation of the framework. Alleles scoring 10 points or more were classified pathogenic and 6-9 likely pathogenic. Within the tiers, we counted lines of evidence independent of the test used to select them: split-sample replication (selected in at least 10 of the 20 splits, with at least three case alleles and an OR above 1 in the validation half), PM3 at moderate strength, PP1 and PVS1. Variant-level FDR significance was recorded but never counted alone. A variant was considered supported if it had at least two lines, at least one of them genetic (split-sample replication, PM3 or PP1), and no conflicting evidence (BS2).

### Statistical computing environment and reproducibility

All tests were two-sided unless stated otherwise (the split-sample replication test was one-sided); group comparisons used Mann-Whitney U, χ² and Fisher exact tests. No statistical method was used to predetermine sample size; every eligible EGP participant was included. Missing covariate values (age for one participant and sex for 192) were set to the cohort median (for sex, female, the more common value), so no participant was excluded from the logistic regression models; REGENIE omits people with a missing covariate, so its gene-level tests included 198,669 participants. The study was observational, so randomisation and blinding did not apply. Confidence intervals were Wald intervals for regression estimates and risk differences, exact (Clopper-Pearson) intervals for penetrance, Wilson intervals for proportions and bootstrap intervals over index families for cascade yield. *P* values are reported exactly, with the smallest given as *P* < 10⁻³⁰⁰. Sex was taken from the health record, and all population analyses were adjusted for it. The study is reported according to the STREGA guidelines [47]. Analyses used Python 3.12.9 (pandas 2.2.2, NumPy 1.26.4, SciPy 1.15.2 and Matplotlib 3.8.4; leidenalg 0.12.0 and python-igraph 1.0.0 for the extended families), R 4.1.2, REGENIE 4.1, PLINK 1.9 and 2.0, KING 2.2.7 and Ensembl VEP 116. Code is archived at Zenodo (https://doi.org/10.5281/zenodo.24335102) [48].

Further information on research design is available in the Nature Portfolio Reporting Summary linked to this article.

### Inclusion and ethics

The study was designed and led by researchers and clinicians in the UAE (M42, the Emirati Genome Program and SEHA Kidney Care) with the Abu Dhabi Department of Health, and addresses a population under-represented in genomic reference data. Its results inform the Abu Dhabi Kidney Genetic Screening programme, which offers genetic testing and counselling to Emirati patients and their families.

### Data availability

Individual-level genomic and health-record data are held by the Emirati Genome Program and are available to researchers through an application to the Abu Dhabi Department of Health, subject to Research Ethics Committee approval and UAE data-protection law. Access is controlled because these are identifiable genomic and health data of UAE nationals, which UAE law requires to be stored and processed within the country; they are therefore not deposited in an international repository such as the European Genome-phenome Archive. Decisions take about four weeks. Requests can be sent to J.Q. Use is limited to the approved project under a data-use agreement, which also sets out the authorship or acknowledgement of the Emirati Genome Program and the Abu Dhabi Department of Health in resulting publications. Approved analyses are run within the EGP secure research environment, from which individual-level data cannot be exported; a Department of Health trusted research environment for approved researchers is planned for 2027. Aggregate variant-level results, including the KGS variant resource, are in the Supplementary Tables, and the aggregate data needed to redraw the figures are deposited with the code at Zenodo (https://doi.org/10.5281/zenodo.24335102) [48]. Source data are provided with this paper. Third-party resources (ClinVar, gnomAD, GenCC and published variant tables [8,17,21]) are available from their sources; the UAE premarital screening gene list [2] is held by the Abu Dhabi Department of Health.

### Code availability

Analysis code is available at Zenodo (https://doi.org/10.5281/zenodo.24335102) under the MIT licence [48].

## Acknowledgements

We thank the participants of the Emirati Genome Program, and the Abu Dhabi Department of Health for its support of the programme.

## Author contributions

C.C. performed the analyses, implemented the KDIGO phenotyping, carried out the background research and prepared the manuscript. A.S.A. provided clinical consultation and contributed to concept and narrative development. T.R.M. and J.Q. supervised the work. D.M.S., H.W. and B.K.O.M.A. contributed the genomic screening and kinship analyses; Ah.A. developed the EGP family reconstruction pipeline (KING relationship inference and Leiden extended families). Am.A., D.J.O., J.A.R., V.R.K., G.K., R.G.C.C.L.C., S.E. and S.Z. processed and quality-controlled the EGP whole-genome sequencing data. M.Al.A, W.M and S.Al.M represented DOH admin and project supervision. S.G.H. provided clinical consultation, contributed to narrative development and reviewed and edited the manuscript. M.Y.A.S. is the principal investigator; he secured funding, supervised the work, contributed to concept development, provided clinical consultation and edited the manuscript. All authors read and approved the final manuscript.

## Ethics

Approved by the Abu Dhabi Department of Health Research Ethics Committee (EGP-2019-001) and the Abu Dhabi Health Research and Technology Ethics Committee (DOH/ADHRTC/2026/407); all participants gave written informed consent. Department of Health approval for publication has been granted.

## Extended Data

**Extended Data Table 1:** Characteristics of cases and controls. Demographics; kidney disease characteristics, including the route of ascertainment (reduced eGFR, albuminuria, both axes, or a record of kidney replacement therapy alone) and kidney replacement therapy received (transplant, dialysis without a transplant record); then comorbidities recorded at any time (diabetes and hypertension, each confirmed by at least two records 30 days apart, and obesity (any record)). Cases met KDIGO criteria; controls had no laboratory evidence of CKD. *P* values: Mann-Whitney for medians, χ² for proportions. Percentages use everyone in the column as denominator (192 people have no recorded sex; one control with no recorded age was assigned the cohort median age, as in the regression analyses (Methods)).

| Characteristic | CKD cases (*n* = 11,642) | Controls (*n* = 187,220); *P* |
|---|---|---|
| Age, years, median (IQR) | 55 (36-70) | 31 (20-43); *P* < 10<sup>−300</sup> |
| Aged under 40 | 3,314 (28.5%) | 126,880 (67.8%); *P* < 10<sup>−300</sup> |
| Aged 60 or over | 5,136 (44.1%) | 10,801 (5.8%); *P* < 10<sup>−300</sup> |
| Female | 6,489 (55.7%) | 97,016 (51.8%); *P* = 2.4 × 10<sup>−16</sup> |
| Inbreeding coefficient *F*, median (IQR) | 0.034 (0.006-0.075) | 0.028 (0.002-0.070); *P* = 1.2 × 10<sup>−19</sup> |
| *F* ≥ 0.0625 (offspring of first cousins or closer) | 3,619 (31.1%) | 54,162 (28.9%); *P* = 6.6 × 10<sup>−7</sup> |
| Kidney: ascertained by reduced eGFR only | 4,687 (40.3%) | - |
| Kidney: ascertained by albuminuria only | 4,740 (40.7%) | - |
| Kidney: ascertained on both axes | 2,042 (17.5%) | - |
| Kidney: record of kidney replacement therapy only | 173 (1.5%) | - |
| Kidney: ICD CKD diagnosis code (N18 or 585) | 6,406 (55.0%) | 0 |
| Kidney: kidney transplant | 690 (5.9%) | 0 |
| Kidney: dialysis without a transplant record | 499 (4.3%) | 0 |
| Characteristic | CKD cases (*n* = 11,642) | Controls (*n* = 187,220); *P* |
| Comorbidity: diabetes | 7,517 (64.6%) | 23,872 (12.8%); *P* < 10<sup>−300</sup> |
| Comorbidity: hypertension | 8,407 (72.2%) | 21,025 (11.2%); *P* < 10<sup>−300</sup> |
| Comorbidity: obesity | 6,536 (56.1%) | 60,172 (32.1%); *P* < 10<sup>−300</sup> |

**Extended Data Fig. 1:**
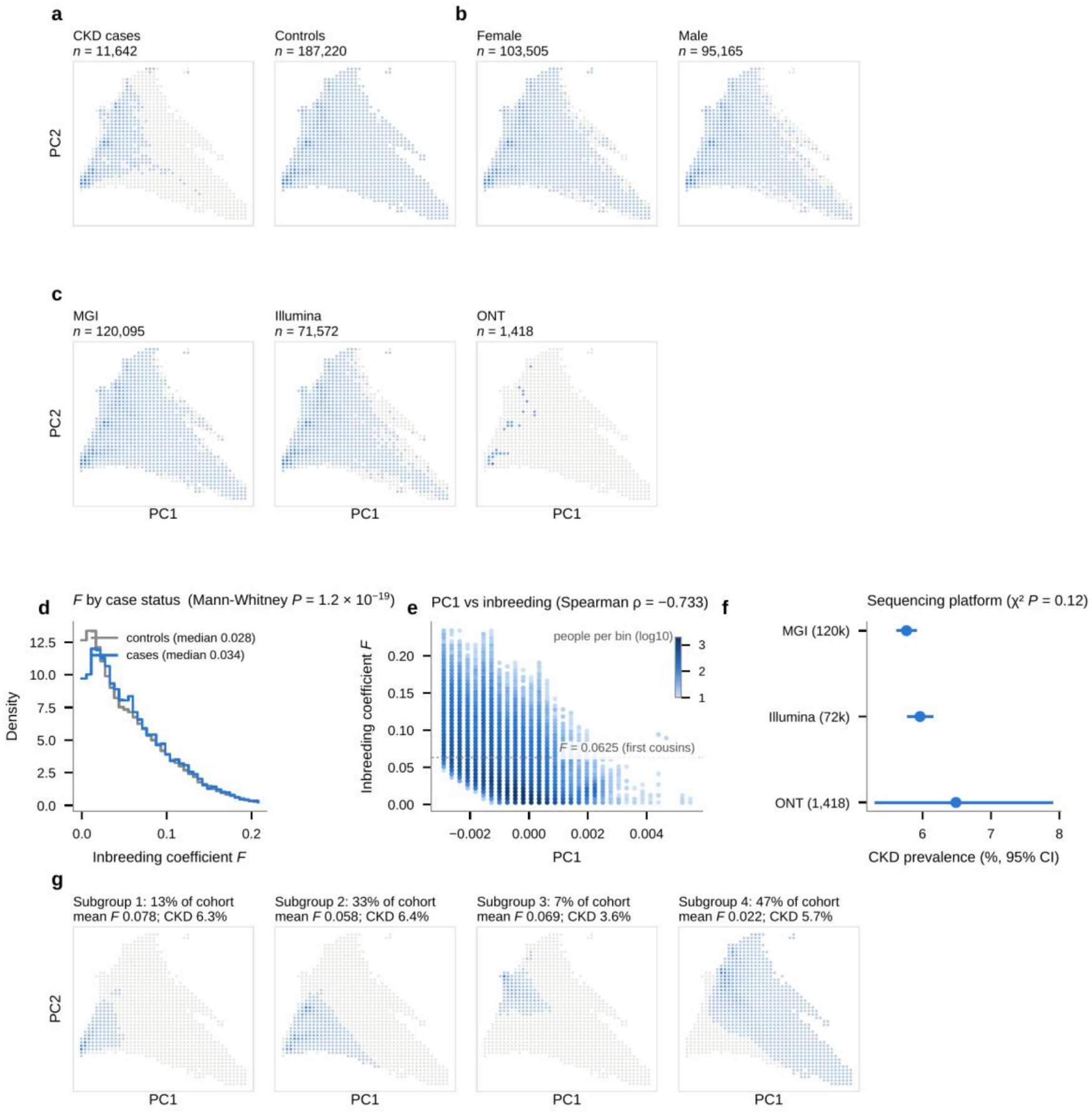
Cohort structure. **a**, Bins of the first two principal components (PC1, PC2) occupied by CKD cases and by controls. **b**, The same for women and men. **c**, The same for each sequencing platform (MGI, Illumina, Oxford Nanopore (ONT)), for the 193,085 genomes with a recorded platform. In **a**-**c**, grey shows the whole cohort and blue the group named, shaded by its share of the bin; bins with fewer than 10 people are suppressed. **d**, Distribution of the inbreeding coefficient *F* in cases and controls (medians 0.034 and 0.028; Mann-Whitney *P* = 1.2 × 10⁻¹⁹). **e**, PC1 against *F* (bins with at least 10 people, shaded by count on a log scale; Spearman ρ = −0.733); dashed line, *F* = 0.0625 (offspring of first cousins). **f**, CKD prevalence by sequencing platform (error bars, Wilson 95% CI; χ² *P* = 0.12 across the three platforms). **g**, The four genetic subgroups (*k*-means on principal components 1-4) on PC1 and PC2, one panel per subgroup (numbered by mean PC1) against the whole cohort in grey, with share of the cohort, mean *F* and CKD prevalence; bins with fewer than 10 people are suppressed.

**Extended Data Fig. 2:**
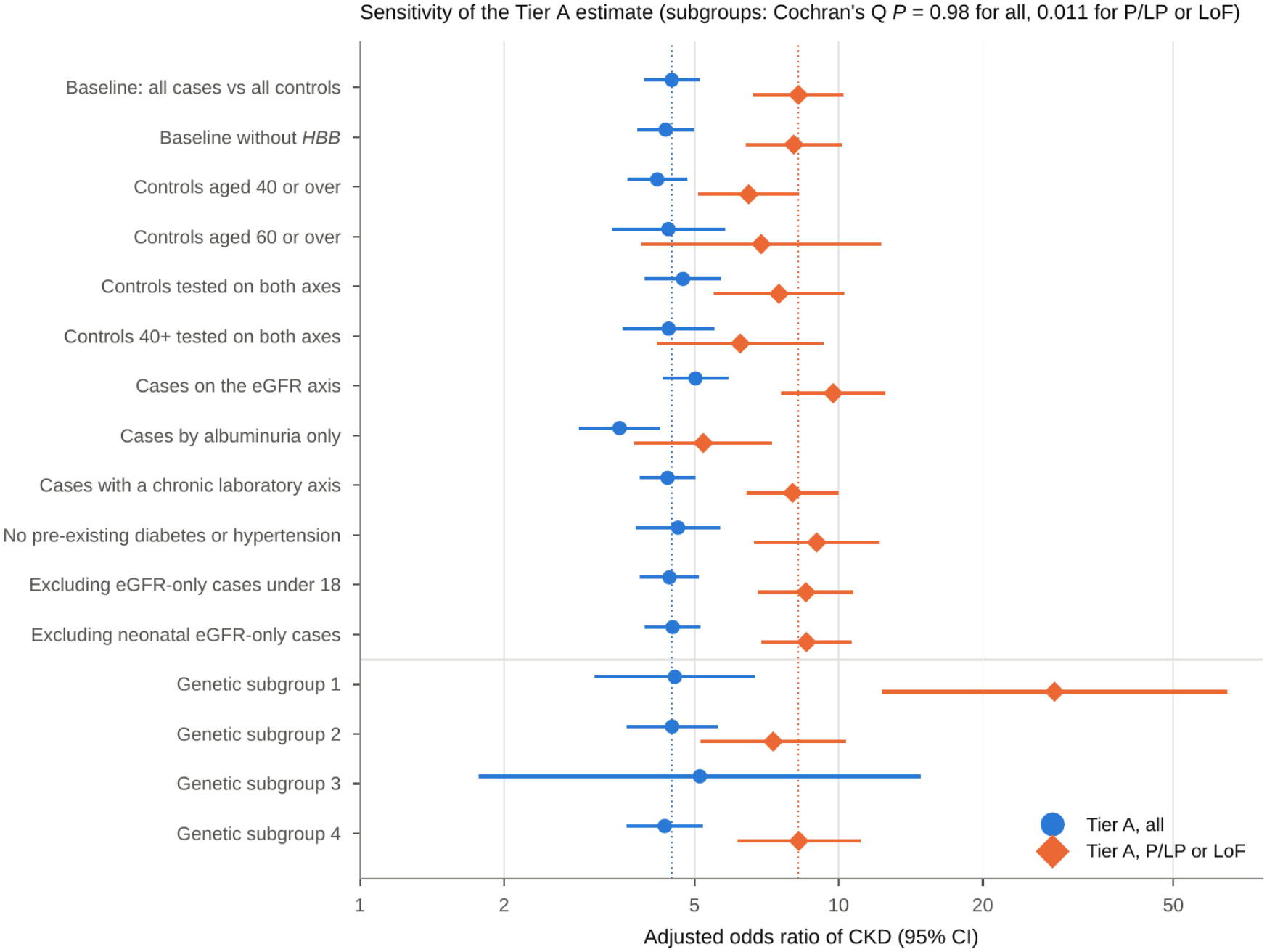
Sensitivity of the Tier A estimate. Adjusted odds ratio of CKD (95% CI) for compatible Tier A genotypes, all (circles) and those with a P/LP or high-confidence LoF variant (diamonds), under alternative control definitions (aged 40 or over, aged 60 or over, tested on both axes, or both), alternative case definitions (eGFR axis, albuminuria only, a chronic laboratory axis, no pre-existing diabetes or hypertension, excluding cases defined only by eGFR before age 18 or in the first year of life), without *HBB*, and within each of the four genetic subgroups (Cochran’s Q *P* = 0.98 for all genotypes; *P* = 0.011 for P/LP or LoF genotypes across the three subgroups with enough carriers for an estimate; for these genotypes the OR was 28.2 in subgroup 1, from 12 control carriers, against 7.3 and 8.3, but 5.7-8.6 within sibships). Dotted lines, baseline estimates.

**Extended Data Fig. 3:**
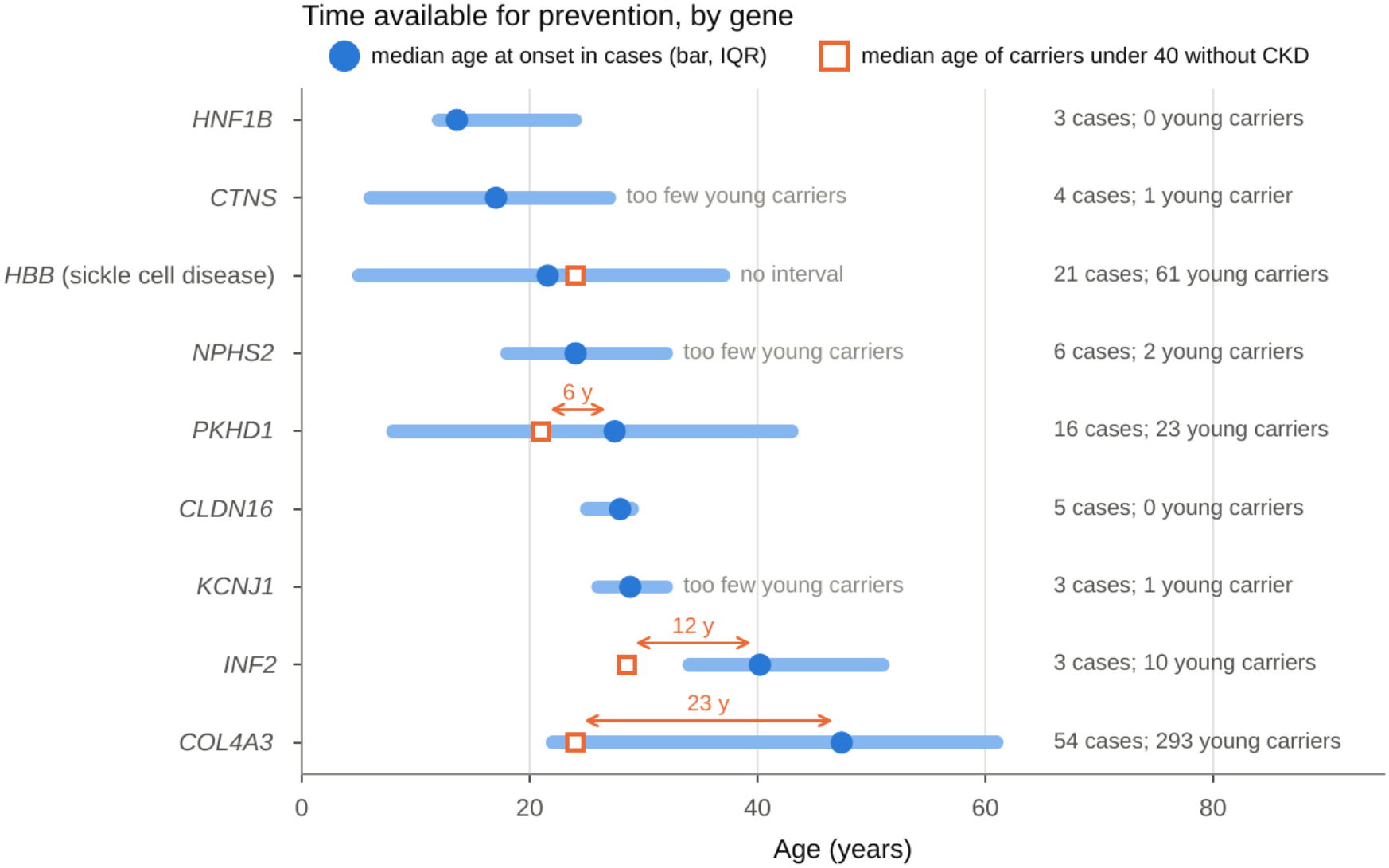
Time available for prevention, by gene. For each gene with at least three cases that carry a compatible genotype in a supported gene, or with a ClinVar P/LP variant (at least two review stars) in a kidney-primary gene, and have a recorded age at onset: median age at onset in those cases (circles; bars, interquartile range) and median age of carriers under 40 without CKD (squares); arrows, the difference in years; no square, fewer than three carriers under 40 without CKD, so no interval is estimated. *HBB*, sickle cell disease genotypes.

**Extended Data Fig. 4:**
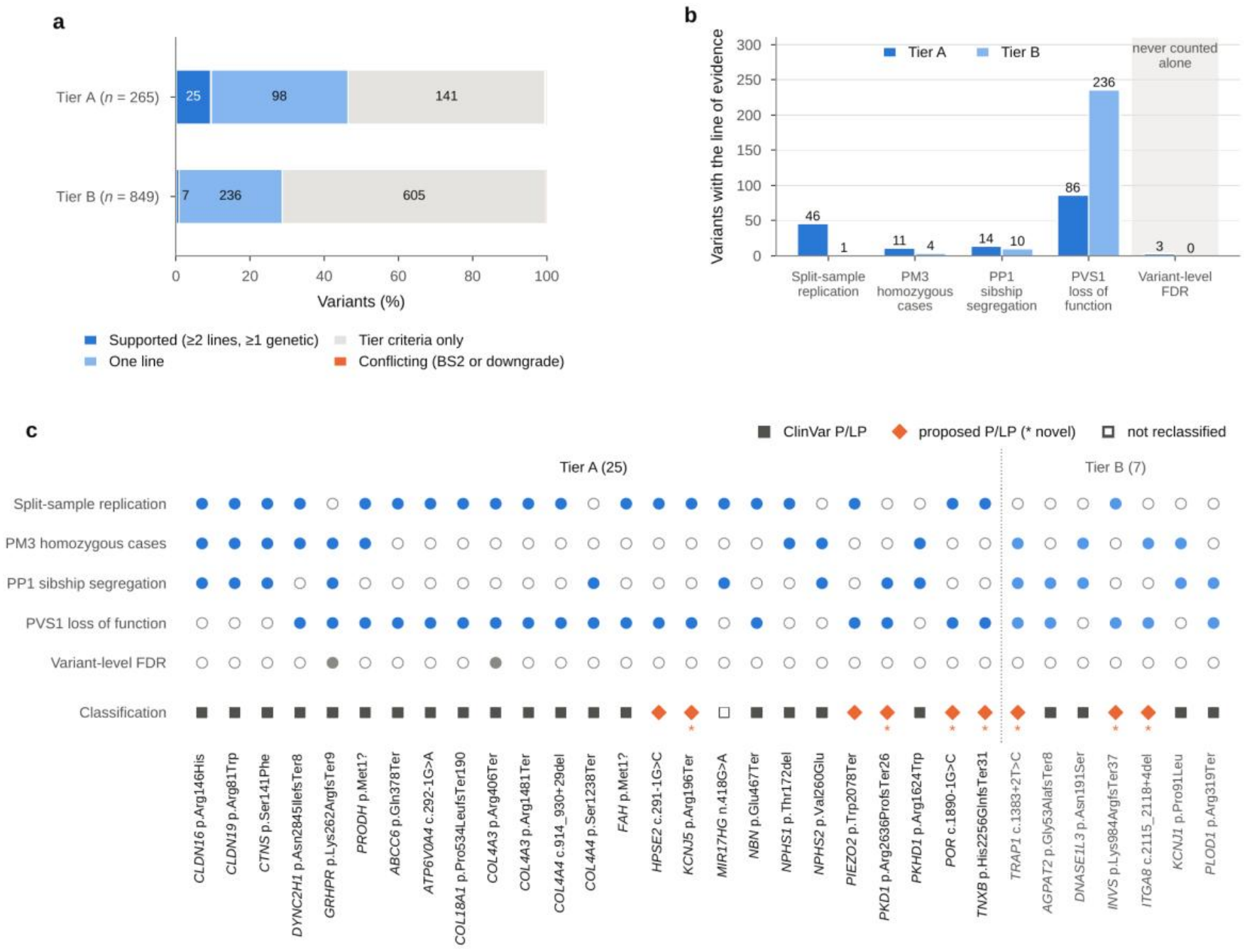
Population evidence for reporting Tier A and B variants. **a**, Evidence grade by tier: supported (at least two lines of evidence independent of the test used to define the tiers, at least one of them genetic, and no conflicting evidence), one line, tier criteria only, or conflicting (BS2 or a downgrade flag). **b**, Variants with each line of evidence, by tier; variant-level FDR significance comes from the same test that defines the tiers and was never counted alone (shaded). **c**, Supported variants: lines of evidence for each variant (filled circles), with ClinVar classification (squares) or a proposed likely pathogenic or pathogenic classification under the ACMG/AMP points framework (orange diamonds; asterisk, novel); *KCNJ5* and *TNXB* alleles are shown but not counted as actionable (Methods).

