## Supplementary figures and images for "Population-scale whole-genome sequencing of Emiratis enables a genomics-driven kidney genetic screening programme"

### Ext Fig 1

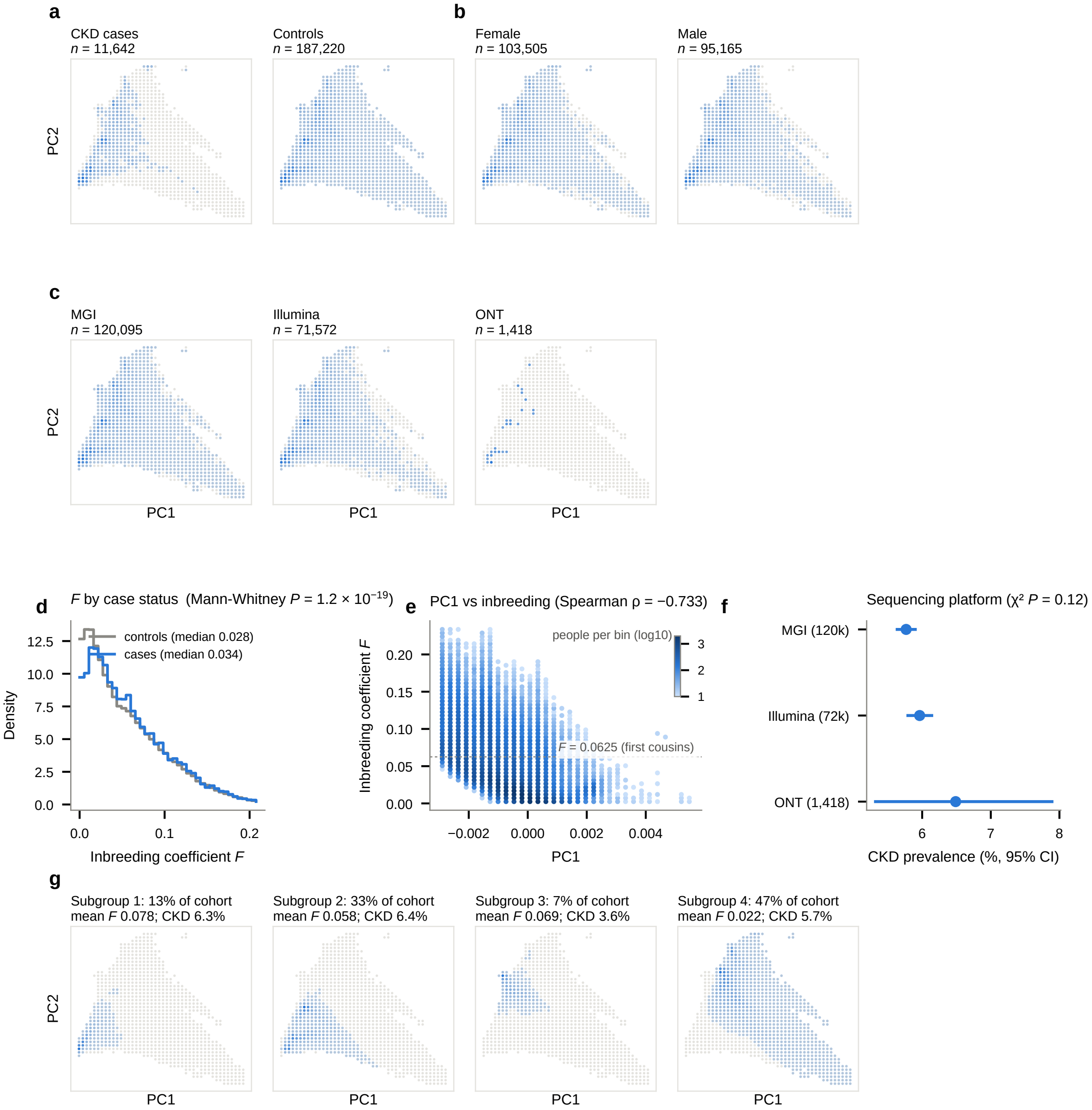


a
CKD cases
$n$ = 11,642
Controls
$n$ = 187,220
PC2
b
Female
$n$ = 103,505
Male
$n$ = 95,165
c
MGI
$n$ = 120,095
Illumina
$n$ = 71,572
ONT
$n$ = 1,418
PC2
PC1
PC1
PC1
d
$F$ by case status (Mann-Whitney $P = 1.2 \times 10^{-19}$)
controls (median 0.028)
cases (median 0.034)
Density
12.5
10.0
7.5
5.0
2.5
0.0
0.0
0.1
0.2
Inbreeding coefficient $F$
e
PC1 vs inbreeding (Spearman $\rho = -0.733$)
people per bin (log10)
3
2
1
$F$ = 0.0625 (first cousins)
Inbreeding coefficient $F$
0.20
0.15
0.10
0.05
0.00
−0.002
0.000
0.002
0.004
PC1
f
Sequencing platform ($\chi^2$ $P = 0.12$)
MGI (120k)
Illumina (72k)
ONT (1,418)
6
7
8
CKD prevalence (%, 95% CI)
g
Subgroup 1: 13% of cohort
mean $F$ 0.078; CKD 6.3%
Subgroup 2: 33% of cohort
mean $F$ 0.058; CKD 6.4%
Subgroup 3: 7% of cohort
mean $F$ 0.069; CKD 3.6%
Subgroup 4: 47% of cohort
mean $F$ 0.022; CKD 5.7%
PC2
PC1
PC1
PC1
PC1

### Ext Fig 2

Sensitivity of the Tier A estimate (subgroups: Cochran's Q $P = 0.98$ for all, 0.011 for P/LP or LoF)

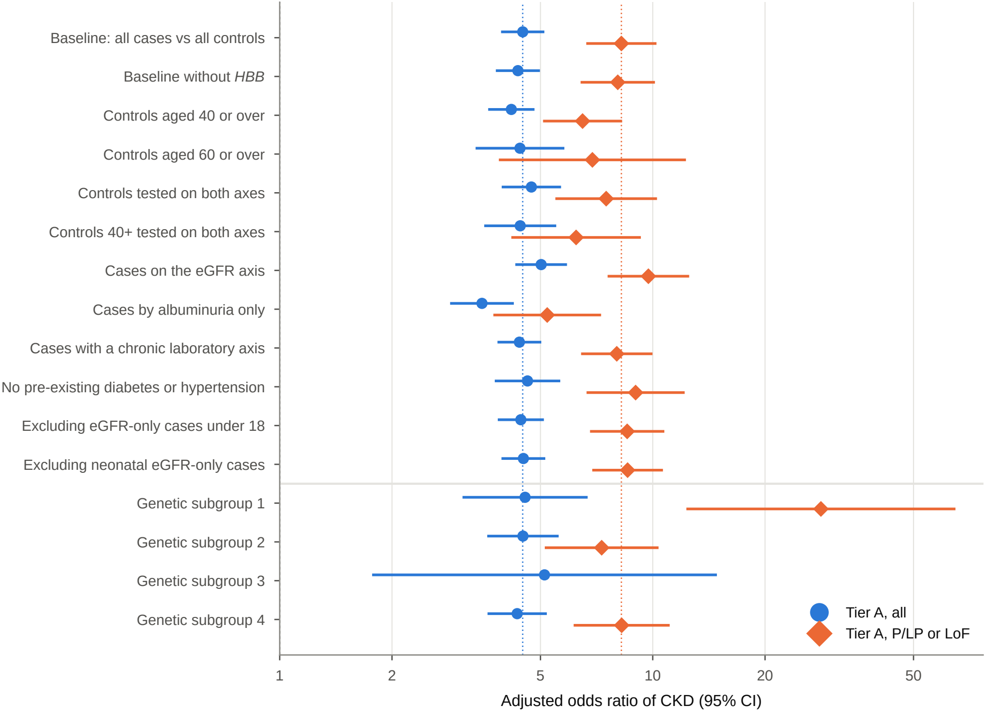

### Ext Fig 3

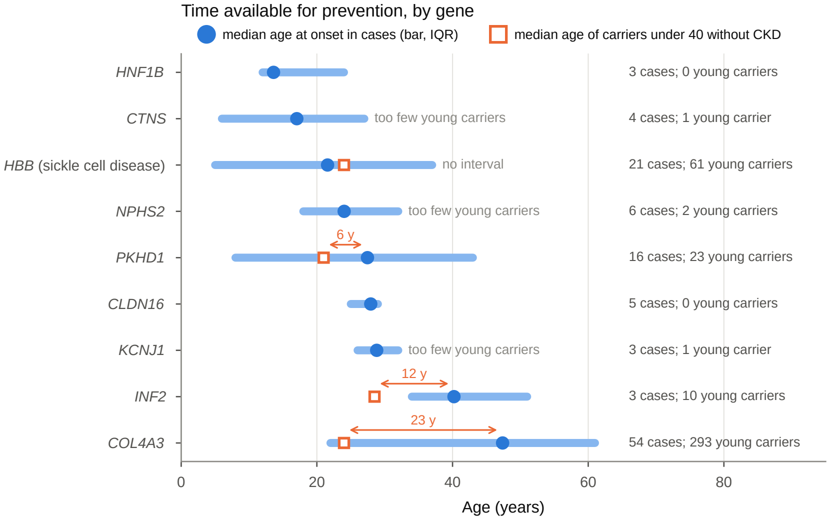

Time available for prevention, by gene
median age at onset in cases (bar, IQR)
median age of carriers under 40 without CKD
HNF1B
3 cases; 0 young carriers
CTNS
too few young carriers
4 cases; 1 young carrier
HBB (sickle cell disease)
no interval
21 cases; 61 young carriers
NPHS2
too few young carriers
6 cases; 2 young carriers
PKHD1
6 y
16 cases; 23 young carriers
CLDN16
5 cases; 0 young carriers
KCNJ1
too few young carriers
3 cases; 1 young carrier
INF2
12 y
3 cases; 10 young carriers
COL4A3
23 y
54 cases; 293 young carriers
0
20
40
60
80
Age (years)

### Ext Fig 4

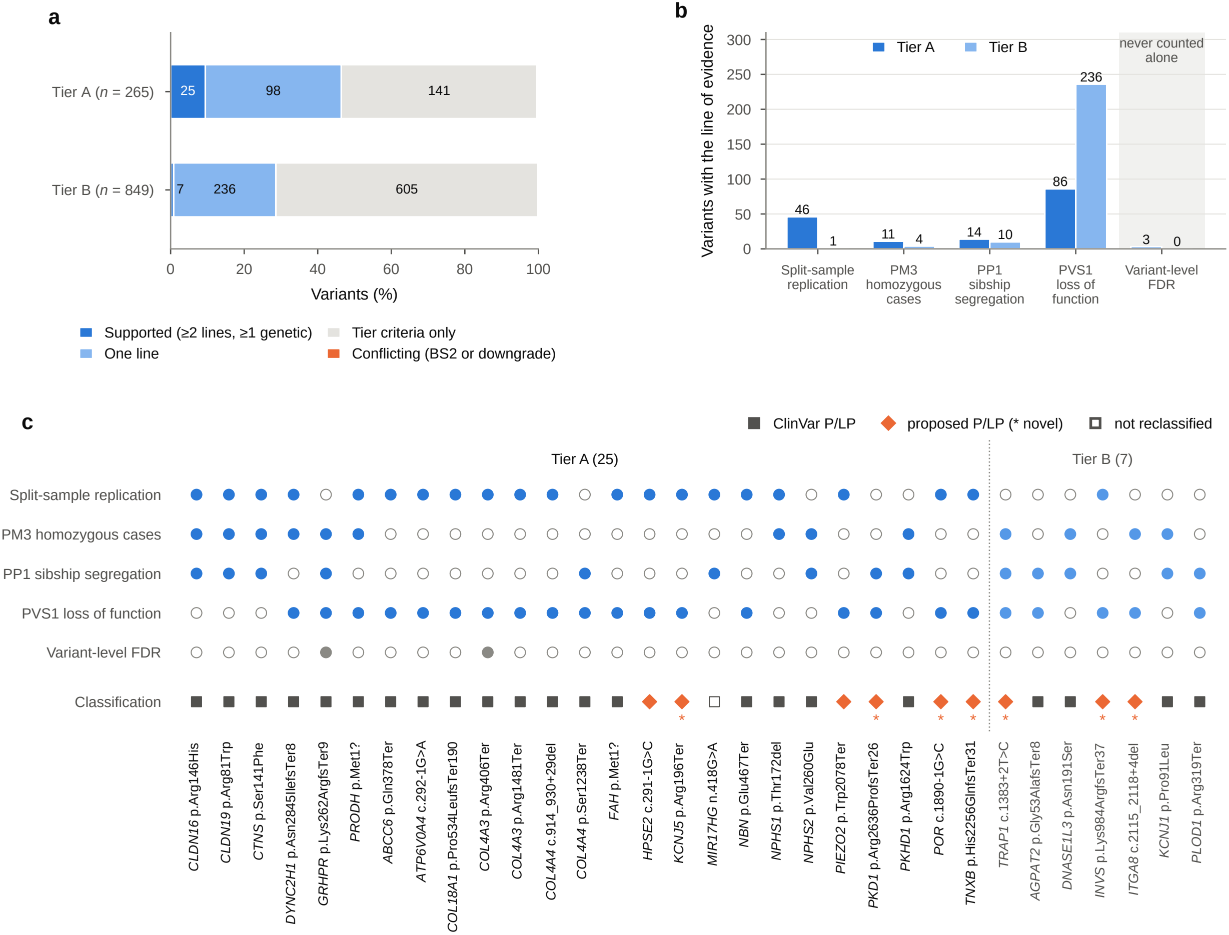

a
Tier A (*n* = 265)
25
98
141
Tier B (*n* = 849)
7
236
605
0
20
40
60
80
100
Variants (%)
Supported (≥2 lines, ≥1 genetic)
One line
Tier criteria only
Conflicting (BS2 or downgrade)
b
Variants with the line of evidence
300
250
200
150
100
50
0
Tier A
Tier B
never counted alone
46
1
11
4
14
10
86
236
3
0
Split-sample replication
PM3 homozygous cases
PP1 sibship segregation
PVS1 loss of function
Variant-level FDR
c
ClinVar P/LP
proposed P/LP (* novel)
not reclassified
Tier A (25)
Tier B (7)
Split-sample replication
PM3 homozygous cases
PP1 sibship segregation
PVS1 loss of function
Variant-level FDR
Classification
*
*
*
*
*
*
*
*CLDN16* p.Arg146His
*CLDN19* p.Arg81Trp
*CTNS* p.Ser141Phe
*DYNC2H1* p.Asn2845IlefsTer8
*GRHPR* p.Lys262ArgfsTer9
*PRODH* p.Met1?
*ABCC6* p.Gln378Ter
*ATP6V0A4* c.292-1G>A
*COL18A1* p.Pro534LeufsTer190
*COL4A3* p.Arg406Ter
*COL4A3* p.Arg1481Ter
*COL4A4* c.914_930+29del
*COL4A4* p.Ser1238Ter
*FAH* p.Met1?
*HPSE2* c.291-1G>C
*KCNJ5* p.Arg196Ter
*MIR17HG* n.418G>A
*NBN* p.Glu467Ter
*NPHS1* p.Thr172del
*NPHS2* p.Val260Glu
*PIEZO2* p.Trp2078Ter
*PKD1* p.Arg2636ProfsTer26
*PKHD1* p.Arg1624Trp
*POR* c.1890-1G>C
*TNXB* p.His2256GlnfsTer31
*TRAP1* c.1383+2T>C
*AGPAT2* p.Gly53AlafsTer8
*DNASE1L3* p.Asn191Ser
*INVS* p.Lys984ArgfsTer37
*ITGA8* c.2115_2118+4del
*KCNJ1* p.Pro91Leu
*PLOD1* p.Arg319Ter
