## Supplementary material for "Population-scale whole-genome sequencing of Emiratis enables a genomics-driven kidney genetic screening programme": Supp Info

M42, Abu Dhabi; SEHA Kidney Care, SEHA Abu Dhabi; Sheikh Khalifa Medical City, SEHA, Abu Dhabi; Khalifa University, Abu Dhabi, United Arab Emirates. Corresponding authors: Javier Quilez (jquilez@m42.ae) and Mohamed Yahya Al Seiari (mseiari@seha.ae).


##### Contents


- Supplementary Note 1. Mechanism groups: sensitivity analyses
- Supplementary Note 2. Population structure, homozygosity and variant prevalence
- Supplementary Note 3. Variant tiers and their chance expectation
- Supplementary Fig. 1. Homozygous calls and purging of pathogenic homozygotes
- Supplementary Tables 1-14 (legends; tables provided as the Excel workbook 'Supplementary Tables')
- Supplementary References


Terms follow the main text. Tier A: qualifying variants with allele-based Fisher $P < 0.05$ and a lower 95% confidence bound of the odds ratio above 1; Tier B: functional, ultra-rare variants enriched in cases without variant-level significance. Actionable: strict ClinVar P/LP or high-confidence LoF variants in genes where loss of function causes disease. Clinical-grade: ClinVar P/LP variants with at least two review stars in kidney-primary genes, in an inheritance-compatible genotype. Supported genes: the six genes robust to leaving out one extended family (*COL4A3*, *CLDN16*, *NPHS2*, *PKHD1*, *HBB* and *CTNS*). Odds ratios are given with 95% confidence intervals.

### Supplementary Note 1. Mechanism groups: sensitivity analyses

All estimates use actionable variants (strict ClinVar P/LP or high-confidence loss-of-function variants in genes where loss of function causes disease) in an inheritance-compatible genotype. Population odds ratios are adjusted for age, sex, the first ten principal components, three-generation family membership and the inbreeding coefficient $F$, with standard errors clustered on extended family; within-sibship odds ratios are Mantel-Haenszel estimates across sibships discordant for genotype.

#### Group estimates

Supplementary Table 4 gives each pre-specified kidney-primary mechanism group four ways (table below). Adjusting for a compatible genotype in any other panel gene changed the group estimates little, so the group signals are not a general marker of panel burden. Metabolic genes (OR 1.45, 0.41-5.14), ADTKD genes (1.83, 0.64-5.19) and complement genes (no carrier cases) had too few carriers to test.

| Mechanism group | Pre-specified genes | Adjusted for other panel genotypes | Whole group without the 10 supported genes and genes confined to one or two families | Within sibships | All 625 genes mapped (Groopman) |
| --- | --- | --- | --- | --- | --- |
| Collagen IV | 1.85 (1.43-2.40) | 1.77 (1.36-2.29) | 1.39 (0.92-2.12) | 1.45 (0.84-2.53) | 1.79 (1.38-2.32) |
| Cystic / ciliopathy | 2.29 (1.75-3.01) | 2.14 (1.63-2.82) | 1.66 (1.26-2.18) | 2.30 (1.28-4.13) | 1.95 (1.51-2.52) |
| Tubular transport | 2.29 (1.59-3.30) | 2.09 (1.45-3.01) | 1.40 (1.02-1.92) | 2.51 (1.34-4.72) | 1.79 (1.30-2.47) |
| Podocyte | 2.45 (1.41-4.26) | 2.41 (1.39-4.18) | 1.34 (0.86-2.08) | 10.52 (2.67-41.49) | 1.78 (1.13-2.80) |
| CAKUT | 1.88 (1.23-2.87) | 1.76 (1.15-2.70) | 1.54 (1.03-2.31) | 1.18 (0.46-3.02) | 1.65 (1.11-2.44) |
| Haemoglobin | 7.82 (4.07-15.04) | 7.85 (4.08-15.11) | - | 6.11 (2.05-18.17) | 5.46 (2.92-10.21) |
| Metabolic / stones | 1.75 (0.51-5.99) | 1.45 (0.41-5.14) | 1.07 (0.70-1.63) | - | 1.24 (0.77-1.99) |

#### Beyond the named genes

Among pre-specified genes, an association remained for cystic and ciliopathy genes after removing the ten supported genes and genes confined to one or two families (OR 1.94, 1.44-2.60; $P = 1.2 \times 10^{-5}$). *PKD1* contributed the most carriers (30 cases and 276 controls; 12.8 excess cases) and *PKD2* a smaller excess (5 cases and 29 controls; gene OR 3.34). *IFT140* carriers showed no excess risk (14 cases and 208 controls).

The remaining tubular transport signal (1.71, 1.20-2.44) came mainly from *SLC4A1* (19 cases and 148 controls; within sibships OR 3.6, $P = 0.11$), where heterozygotes were counted as compatible genotypes. Two alleles accounted for most carriers: c.2573C>A (p.Ala858Asp; 10 heterozygous cases and 98 heterozygous controls, one homozygous case; allele OR 1.60, 0.82-3.13), which causes distal renal tubular acidosis in the homozygous state, and a 27-bp in-frame deletion, c.1199_1225del (4 cases and 28 controls), consistent with the Southeast Asian ovalocytosis allele. Because neither is an established dominant distal renal tubular acidosis allele, we do not interpret this signal further.

Among the suggestive genes, the *KCNJ1* signal came from homozygotes for c.272C>T (3 cases and 2 controls), and the *SLC5A2* signal from homozygotes for c.885+5G>A (3 cases and 5 controls). Biallelic *SLC5A2* variants cause familial renal glucosuria, which is usually benign, and glucosuria may prompt urine testing; we therefore keep *SLC5A2* as suggestive only.

#### Within-sibship estimates for the reported genes

Pooled across the six supported genes, a compatible genotype raised the odds of CKD 4.52-fold within sibships (95% CI 2.61-7.84). Estimates could be made for *COL4A3* (1.90, 0.88-4.12), *PKHD1* (8.32, 1.89-36.68) and *HBB* (2.81, 1.23-6.43); in the other three, every or nearly every carrier inside a discordant sibship was affected (*CLDN16*, 5 of 5; *NPHS2*, 6 of 7; *CTNS*, 2 of 2). Genes confined to one or two families and the other FDR-significant genes had too few discordant sibships to estimate.

#### Genes added from the 625-gene map

Assigning every panel gene to a mechanism from the disorders listed by Groopman et al.[8] added genes to each group that carried no detectable risk (ORs 0.66-0.77 for the added genes in the cystic, tubular, podocyte and CAKUT groups). Too few of their carriers had ClinVar P/LP variants with at least two stars to test whether this reflects weaker variant evidence. None of the syndromic groups was associated with CKD: other multisystem syndromes 1.11 (0.95-1.30), inborn errors of metabolism 1.48 (0.78-2.82), vascular and connective tissue 1.37 (0.81-2.31) and tumour predisposition 1.46 (0.63-3.37). Amyloidosis and autoinflammatory genes gave 1.45 (1.03-2.04), largely from one *TTR* allele, which we treat as a hypothesis.

##### Severity and presentation among cases

Among cases, carriers in each group were compared with other cases, adjusting additionally for confirmed diabetes and hypertension.

| Mechanism group | Kidney replacement therapy, % (adjusted OR) | eGFR G4-G5, % (adjusted OR) | UACR A3, % (adjusted OR) | Albuminuria only, % (adjusted OR against eGFR only) |
|---|---|---|---|---|
| Other cases | 10% | 16% | 22% | 41% |
| Collagen IV | 24% (2.33, 1.40-3.87) | 16% (0.99, 0.53-1.87) | 35% (1.92, 1.21-3.05) | 52% (2.13, 1.22-3.73) |
| Podocyte | 52% (8.00, 3.29-19.44) | 20% (1.27, 0.49-3.30) | 36% (1.54, 0.68-3.48) | 36% (1.29, 0.34-4.86) |
| Cystic / ciliopathy | 45% (6.89, 4.20-11.31) | 37% (3.02, 1.86-4.90) | 18% (0.73, 0.39-1.37) | 26% (0.62, 0.32-1.22) |
| Tubular transport | 29% (2.90, 1.54-5.45) | 18% (1.24, 0.56-2.74) | 35% (1.76, 0.88-3.53) | 35% (1.21, 0.55-2.64) |
| CAKUT | 14% (1.39, 0.57-3.39) | 29% (2.18, 1.00-4.75) | 20% (0.83, 0.38-1.81) | 40% (1.04, 0.48-2.26) |
| Haemoglobin | 4% (-) | 25% (0.96, 0.34-2.68) | 33% (1.48, 0.57-3.88) | 21% (0.43, 0.13-1.47) |

Carrier cases were younger than other cases in the podocyte (median 34 versus 56 years), haemoglobin (18 versus 56) and cystic groups (47 versus 56). Among people without CKD, carriers in cystic genes were more likely to have a cystic kidney diagnosis code than any other kidney code (OR 9.95, 5.26-18.82); specificity tests for the other pre-specified pairings were not significant.

##### Carrier testing and management

Among carriers under 40 without CKD, 7-16% by group had ever had UACR measured, against 12% of all people under 40 without CKD. Of the 88 cases and 133 young carriers with clinical-grade genotypes, 41 and 88 carried a genotype with a gene-specific therapy, and 65 and 105 one with a therapy or a management change (gene list in Supplementary Table 14).

#### Supplementary Note 2. Population structure, homozygosity and variant prevalence

All estimates use the 198,862 analysed participants (11,642 cases) and QC-passing autosomal variants with allele frequency below 1% (Methods).

##### Absence from global references

Of 20,048 protein-altering variants in the 606 panel genes that passed quality control, including those seen once or twice, 51.4% were absent from every gnomAD release and 93.1% from gnomAD Middle Eastern samples. Of the 1,114 QVs, 961 (86.3%) were absent from gnomAD Middle Eastern samples.

##### Homozygosity against Hardy-Weinberg and inbreeding expectations

| Variant set | Variants | Homozygotes | HWE expected | Fold over HWE (95% CI) | Observed / *F*-adjusted | Observed / subgroup-adjusted |
|---|---|---|---|---|---|---|
| All QC-passing rare SNVs | 16,267 | 7,969 | 773 | 10.3 (10.1-10.5) | 0.60 | 0.64 |
| All QC-passing rare indels | 5,732 | 2,331 | 74 | 31.4 (30.1-32.7) | 1.25 | 1.29 |
| Tier A+B QV SNVs | 920 | 866 | 51 | 17.1 (15.9-18.2) | 0.62 | 0.60 |
| Strict P/LP SNVs | 2,852 | 371 | 38 | 9.8 (8.8-10.9) | 0.35 | 0.37 |
| Clinical-grade (kidney-primary, ≥2 stars) | 611 | 239 | 31 | 7.6 (6.7-8.6) | 0.49 | 0.57 |
| Variants removed by QC (implausible homozygosity) | 258 | 13,677 | 36 | 384 (377-390) | 18.9 | 19.4 |

Variants removed by quality control for implausible homozygosity carried a 384-fold excess of homozygotes over Hardy-Weinberg expectation and 19-fold over the inbreeding expectation, a pattern of genotyping artefact rather than consanguinity. At the cohort's mean $F$ (0.044), inbreeding is expected to raise homozygote frequency 443-fold for an allele at frequency $10^{-4}$, 45-fold at $10^{-3}$ and 5-fold at $10^{-2}$ (626-, 63- and 7-fold at $F = 0.0625$). The $F$-adjusted expectation over-predicts homozygosity of rare variants generally (0.60 for all SNVs), so selection is tested within allele-count bins against reference SNVs.

#### Purging

Against 3,942 non-damaging or ClinVar benign SNVs in the same allele-count bin, homozygote rate ratios were 0.69 (0.62-0.77) for 1,431 strict P/LP SNVs, 0.75 (0.59-0.95) for LoF variants not in ClinVar as P/LP and 1.17 (1.11-1.23) for damaging missense variants. With the subgroup-adjusted expectation the ratios were 0.64 (0.57-0.71), 0.65 (0.51-0.83) and 1.01 (0.96-1.06), and with FROH in place of $F$ they were unchanged (0.69, 0.75, 1.17). Most reference SNVs are ClinVar submissions of uncertain significance or benign classification, so they are not a random sample of neutral variation (Supplementary Fig. 1c).

#### Runs of homozygosity

Runs of at least 3 Mb were found in 170,157 people; FROH correlated with the heterozygosity-based $F$ (Spearman $\rho = 0.78$), and 15.9% of people had FROH $\geq 0.0625$ (29.1% by heterozygosity $F$). Median run length around a supported homozygous SNV call was 10.8 Mb. In people with $F \geq 0.0625$, the share of homozygous calls inside a run was 82% for strict P/LP SNVs (234 calls), 76% for other QC-passing SNVs, 69% for Tier A+B SNVs, 47% for other QC-passing indels and 32% for strict P/LP indels (111 calls), against 7% for indels and 22% for SNVs removed by quality control. Shares were lower at $F < 0.0156$ (0-52%), as expected for short, old runs that the sparse SNP set cannot detect (Supplementary Fig. 1b). All 15 homozygotes for *COL4A3* c.1216C>T, *NPHS2* c.779T>A and *CLDN16* c.437G>A were inside a run, as were 2 of 3 for *CTNS* c.422C>T and 24 of 31 for *PKHD1* c.4870C>T. Homozygous P/LP indel calls outside a run should be confirmed before reporting. Recounting clinical-grade genotypes without the 32 indel homozygous calls outside a run changed the CKD odds ratio from 10.85 (95% CI 8.19-14.36; 88 cases) to 11.54 (8.60-15.50; 80 cases), and without any indel homozygous call to 11.25 (8.35-15.17; 77 cases), so these calls do not drive the clinical-grade estimates.

#### Founder alleles

Of 1,312 strict P/LP alleles carried by at least five people, 709 (54%) were concentrated in one genetic subgroup (FDR 5%; median 84% of carriers in the top subgroup, 2.1 times its share of the cohort). Alleles at least tenfold more frequent than in gnomAD were nearly all concentrated (80 of 81) and occurred in a median of 56 extended families; alleles absent from gnomAD occurred in a median of 6. HbS was carried by 1 in 59 participants, 65% of them in the least inbred subgroup (47% of the cohort; mean $F$ 0.022). *PKHD1* c.4870C>T was carried by 1 in 118 overall and 1 in 67 in subgroup 2.

#### Founder alleles in other Gulf populations

We matched EGP QVs on gene and coding change to the 128 ClinVar or HGMD pathogenic and likely pathogenic variants in kidney genes reported in 6,045 Qatari genomes[17]. Nine of the 1,114 QVs were among them (five in Tier A: *COL4A3* c.1216C>T, two Qatari heterozygotes; *CLDN16* c.437G>A, one; *FAH* c.1A>G, three; *PKHD1* c.2854G>A, four; *MMACHC* c.394C>T, one), all at allele frequencies below $4 \times 10^{-4}$ and none homozygous. *PKHD1* c.4870C>T, carried by 1 in 118 Emiratis and classified pathogenic in ClinVar since 2016, was not observed, nor was *NPHS2* c.779T>A. *CTNS* c.422C>T was also absent, but it entered ClinVar only in August 2019, so its absence may reflect the scope of the Qatari table. None of the four high-penetrance alleles was among the founder variants of a Saudi clinical exome cohort[21] or the variants proposed for reclassification as benign from Saudi population data[49]. These resources list known pathogenic variants only and cannot test the novel or non-ClinVar QVs.

#### Carrier burden in recessive genes

| Allele set | Alleles (genes) | Carriers | Biallelic per 1,000, observed (O/E) | Carrier couples in trios, observed vs expected |
| --- | --- | --- | --- | --- |

| | | | | |
|---|---|---|---|---|
| Clinical-grade, kidney-primary recessive | 597 (62) | 9.8% (1 in 10) | 1.81 (0.60) | 47 of 6,745 (0.7%) vs 86 |
| Actionable, kidney-primary recessive | 2,139 (84) | 14.5% (1 in 7) | 4.12 (0.95) | 58 (0.9%) vs 123 |
| Actionable, all panel recessive genes | 6,460 (396) | 30.4% (1 in 3) | 8.02 (0.86) | 116 (1.7%) vs 256 |

*HBB* dominates the clinical-grade set (1 in 19 carriers; *PKHD1* 1 in 81). The $F$-based model over-predicted carrier couples among consanguineous parents (25 observed against 54 expected at offspring $F \geq 0.0625$; 10 against 10 at $F < 0.0156$), so planning figures should use observed rates.

#### Panel efficiency

For clinical-grade genotypes, genes ranked by excess cases in one half of 20 family-preserving splits captured, in the other half, 56% (top 10 genes), 68% (top 20) and 82% (top 50) of the excess. For the broader actionable layer the corresponding figures were 27%, 32% and 38%, and the in-sample ranking (17 genes holding 50% of the excess) did not replicate.

#### Replication of case-enriched variants and reclassification candidates

Of 7,665 variants in the Tier A pool, 82 were selected in at least half of 20 splits with an odds ratio above 1 in the validation half, against 52 under a null phenotype simulated from covariates (estimated false discovery about 63%); 10 also had a split-sample $P < 0.05$ in at least half of their selections, against 7 under the null. None of the replicated variants outside ClinVar P/LP (*GNB1*, *SLC37A4* and *PIEZO2*) was in a kidney-primary gene. One stable candidate had independent phenotype support: *PKD1* c.7906_7907insCTGC (4 carriers, 3 cases; cystic kidney code in 3; in the duplicated region). *EYA1* c.1241C>A (3 carriers, all cases) had no hearing-loss or CAKUT code and is not supported.

#### Second diagnoses

No case with a clinical-grade genotype had one in a second gene (0 of 88; 0.3 expected if independent). Among cases with an actionable kidney-primary genotype, 6 of 306 (2.0%) had genotypes in two genes (3.9 expected).

#### MODY genes and diabetes

Carriers of *HNF1A* P/LP or high-confidence LoF variants (15 alleles, 54 carriers) had confirmed diabetes more often than non-carriers (33.3% against 15.8%; adjusted OR 3.94, 2.01-7.73), diabetes first recorded before 35 (16.7% against 3.7%; 5.13, 2.50-10.52), a diabetic-CKD code (16.7% against 4.4%; 8.00, 3.48-18.36) and CKD (13.0% against 5.9%; 2.81, 1.20-6.55). *HNF4A* P/LP carriers (28) also had more diabetes (adjusted OR 3.66, 1.28-10.47). Within sibships the *HNF1A* estimate was imprecise (diabetes OR 0.60, 0.13-2.79; 26 sibships). Because age at first diabetes record is truncated at 2014, these results are hypothesis-generating: some CKD coded as diabetic may be monogenic diabetes.

### Supplementary Note 3. Variant tiers and their chance expectation

The test set comprised rare variants (allele frequency below 1% and minor allele count of at least 3 among the 198,862 analysed participants) in the 606 panel genes that passed quality control: 13,434 variants. Of these, 7,665 had functional support (strict ClinVar P/LP, high-confidence LoF, REVEL ≥0.7, CADD ≥25 or SpliceAI ≥0.5) and formed the pool for selection; ClinVar P/LP variants at 1-5% were exempted from the frequency ceiling, which added one variant to the pool and none to either tier. Each pool variant was tested with an allele-based Fisher exact test of case against control allele counts, with the Haldane-Anscombe odds ratio.

Tier A variants had $P < 0.05$ and a lower 95% confidence bound of the odds ratio above 1: 265 variants in 166 genes, of which 107 (40.4%) were ClinVar P/LP and 63 (23.8%) novel. Computed exactly from each variant's hypergeometric distribution of case alleles given its minor allele count, 164.7 Tier A selections were expected by chance, so about 100 reflect case enrichment beyond chance and about three in five selections are expected false positives. Tier B variants were functional, absent from gnomAD genomes or at a frequency below $10^{-4}$, had an odds ratio above 1 and at least two case carriers, and did not meet Tier A: 849

variants in 320 genes, of which 236 (27.8%) were ClinVar P/LP. Together the tiers held 1,114 QVs in 365 genes, 264 (23.7%) of them novel and 961 (86.3%) absent from gnomAD Middle Eastern samples (Fig. 1b).

#### Novel variants

By class, chance explained about 43 of the 107 ClinVar P/LP Tier A selections (expected 42.7) but most selections in the other classes: LoF variants not classified P/LP in LoF-mechanism genes, 42 observed against 33.5 expected; other functional variants absent from gnomAD genomes, 65 against 50.5 (Poisson $P = 0.028$); and those present in gnomAD, 48 against 35.8 ($P = 0.03$). Novel variants therefore contributed a real but small excess that variant-level tests could rarely separate from chance, because most were carried by few people (median 6 carriers for novel Tier A variants). Variants seen once or twice (12,585 of 27,942 genotyped variants, below the minimum minor allele count of 3) were not tested; crudely, functional variants of this kind absent from ClinVar were carried by 0.018 people per case and 0.022 per control, and private homozygotes (a single homozygote) for functional variants in recessive genes were found in 7 cases and 79 controls (0.60 and 0.42 per 1,000; OR 1.43, $P = 0.35$). Within sibships, novel functional variants in compatible genotypes showed no class-wide excess (697 discordant sibships; conditional logistic OR 0.95, 0.81-1.13), which limits any pathogenic subset to at most about 3% of novel compatible genotypes if it carried an OR of 5, or 1.4% at an OR of 10 (script novel_variant_checks.py). A further 104 novel LoF QVs reached likely pathogenic on annotation alone but, without evidence of CKD association in this cohort, are not proposed for reporting.

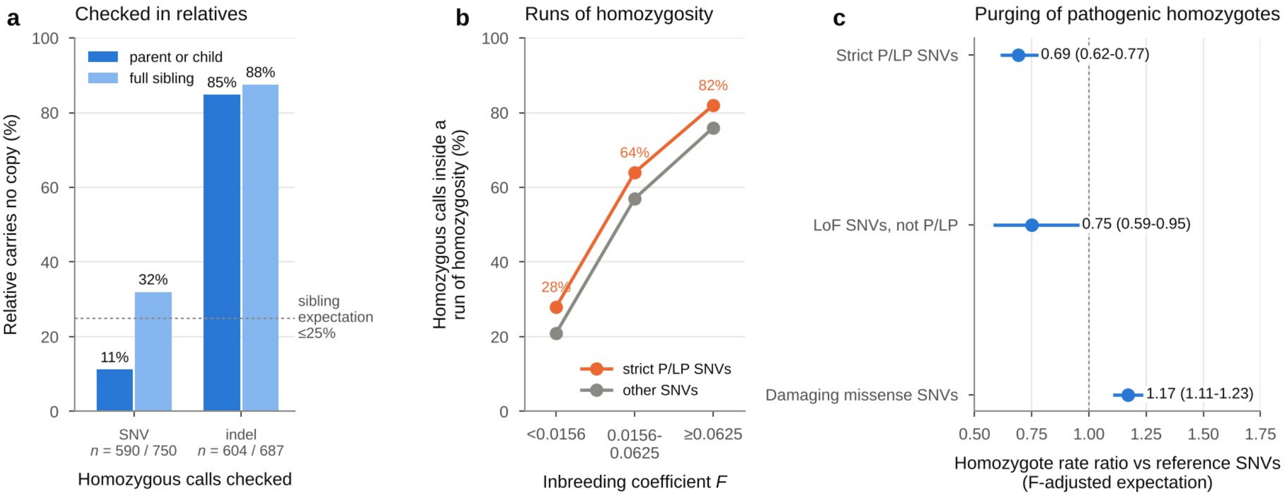


**Supplementary Fig. 1 | Homozygous calls and purging of pathogenic homozygotes.** **a**, Percentage of rare homozygous calls for which a sequenced parent or child (dark) or a full sibling (light) carried no copy of the allele, for SNVs and indels (numbers of pairs below); a parent or child of a true homozygote always carries a copy, and a sibling carries none with a probability of at most 25%. **b**, Percentage of homozygous calls inside a run of homozygosity for strict ClinVar P/LP SNVs and other SNVs, by inbreeding coefficient $F$. **c**, Homozygote rate ratio by variant class relative to the $F$-adjusted expectation, against non-damaging or ClinVar benign SNVs of the same allele count (Poisson regression; 95% CI).

### Supplementary Tables

*Supplementary Tables 1-14 are provided as one Excel workbook ('Supplementary Tables'), one table per sheet; each sheet opens with the title and legend below. The README sheet lists the script and log behind each table.*

**Supplementary Table 1 | Case ascertainment by KDIGO axis.** CKD cases ($n$ = 11,642) by the axis on which KDIGO criteria were met (chronic reduced eGFR, chronic albuminuria, both, or a record of kidney replacement therapy (KRT) without laboratory criteria), with and without a KRT record, and the share of cases with a CKD diagnosis code or other recorded kidney events.

**Supplementary Table 2 | Qualifying variants.** All 1,114 qualifying variants (QVs): 265 Tier A and 849 Tier B. Allele-based odds ratios (Haldane-Anscombe correction) and Fisher exact P compare allele counts in cases and controls; FDR q is across all tested variants. Annotation is on the MANE Select transcript (Ensembl VEP 116). Novel, absent from ClinVar and from every gnomAD release. ACMG/AMP criteria use only evidence independent of the tier criteria (Methods): PVS1, predicted loss of function; PS4, case enrichment; PM3, homozygous cases in a recessive gene; PP1, segregation in sibships; PM2_sup, absence from gnomAD; PP3, computational evidence; BS2, unaffected adult homozygotes.

**Supplementary Table 3 | Gene-level association.** Gene-level P values from REGENIE v4.1 burden tests (four annotation masks at allele-frequency thresholds of 1% and 0.1%) combined per gene by the aggregated Cauchy association test (ACAT), under additive and recessive models; FDR q across genes tested under each model. Five genes tested (B3GALNT2, MBD4, PIGM, PUS3 and RBCK1) are not on the panel: their masks hold variants inside panel-gene coordinates that annotation assigned to these overlapping genes. Kidney-family FDR q, the pre-specified secondary analysis: Benjamini-Hochberg within the pre-specified kidney-primary genes (127 listed, 113 on the panel; 110 tested under the additive and 93 under the recessive model; Supplementary Table 13), blank for other genes.

**Supplementary Table 4 | Mechanism groups.** CKD odds ratios for a compatible genotype in any gene of each mechanism group against none, for the whole group, the pre-specified kidney-primary genes and the group without its named genes; within-sibship Mantel-Haenszel odds ratios; competitive P against 1,000 random gene sets of the same size; presentation and age of carrier cases. Rows labelled 'adjusted for a compatible genotype in any other panel gene' give the population model shown in Fig. 2b (age, sex, ten principal components, three-generation family membership and $F$; standard errors clustered on extended family).

**Supplementary Table 4b | Within-family tests and genotype by severity and presentation among cases.** Oligogenic inheritance tested within sibships (conditional logistic regression on the number of genes carrying a P/LP or LoF variant, in any genotype); sibling recurrence ratio (λs; observed affected siblings against the number expected from age and sex) by the proband's genotype; in 12,660 trios, the transmission disequilibrium test and homozygous children of two heterozygous parents, with children aged 40 or over without CKD as the comparison group; carrier frequency among cases with kidney replacement therapy (KRT) against other cases (Fisher exact test); and, among cases, odds ratios for presentation and severity by mechanism group, adjusted for diabetes and hypertension. An OR near 1 for two or more genes beyond the linear trend means that multi-gene risk is what independent per-gene effects predict.

**Supplementary Table 5 | Tier A genotypes in-sample and in split-sample validation.** Excess yield of compatible genotypes (percentage of cases minus percentage of controls) when Tier A variants were selected in one half of the cohort and measured in the other, over 20 splits that kept families together, by ClinVar class, for the observed phenotype and for a phenotype simulated from covariates alone (null); for the observed phenotype, also in half-2 cases with a family-history code, a specific tubulopathy code, a kidney transplant or any of the three, against all half-2 controls (median variants selected as in the matching row without an indication).

**Supplementary Table 6 | Age at onset by gene and the interval to onset.** Median age at CKD onset among cases with a compatible genotype, median age of carriers under 40 without CKD, and the difference (interval; cross-sectional estimate). Genes with at least three cases with a supported-gene genotype or a ClinVar P/LP variant (at least two review stars) in a kidney-primary gene. Across all cases, those with a supported-gene genotype had a median age at onset of 31 years (n = 106) against 51 years in other cases

(Mann-Whitney $P = 1.4 \times 10^{-9}$); in cases with onset from 2015, after records began, the medians were 39 years (n = 82) and 51 years ($P = 2.8 \times 10^{-5}$).

**Supplementary Table 7 | Early signs of kidney disease in young controls.** Signs of kidney disease in controls under 40 whose Tier A genotype includes a ClinVar P/LP or high-confidence LoF variant (253) and in those with a clinical-grade genotype (two-star ClinVar P/LP variant in a kidney-primary gene; 133), against other controls under 40: percentage with each sign and odds ratio adjusted for age, sex, ten principal components and F; for all, after excluding people with a first-degree relative with CKD, after additional adjustment for healthcare use (log of one plus the number of record dates), and both. Reduced eGFR is compared among people with an eGFR stage; code groups are defined in Supplementary Table 10.

**Supplementary Table 7b | Diagnostic yield by referral indication.** Proportion of cases with each clinical indication who carry a compatible genotype, by evidence category, with the odds ratio against other cases, the control background and the number needed to test (people tested per genotype found). Code lists are in Supplementary Table 10.

**Supplementary Table 8 | Variants with EGP evidence beyond the test that defines the tiers.** The 10 QVs not classified P/LP in ClinVar with at least two lines of EGP evidence independent of the tier criteria (of the 32 such QVs; Supplementary Table 2), scored under the ACMG/AMP points framework: criteria met, points, proposed classification, carrier counts and the gene-level review. Five LoF alleles in kidney genes reached a proposed likely pathogenic or pathogenic classification and are proposed for ClinVar submission.

**Supplementary Table 9a | CKD in relatives by familial genotype.** CKD among relatives of genetically diagnosed index cases who carry the family's compatible genotype, who are heterozygous carriers in a recessive gene, or who carry neither; odds ratios against non-carrier relatives adjusted for age and sex, by degree of relationship and evidence category. Tier variants were selected in-sample.

**Supplementary Table 9b | CKD in relatives by genotype class and age.** For each evidence category: CKD among relatives with the familial genotype by inheritance class and degree (median age), age- and sex-adjusted odds ratios against non-carrier relatives by class, CKD by age band, and delayed-entry cumulative incidence by ages 40, 60 and 70 in families ascertained through an affected index case. Counts by degree for all classes together are in Supplementary Table 9a.

**Supplementary Table 9c | Cascade yield by degree of relationship.** Relatives tested, relatives with the familial genotype (with CKD; under 40 without CKD; under 18), heterozygous carriers and non-carriers, and the number tested per young carrier found, by degree of relationship and evidence category; one index case per family.

**Supplementary Table 9d | Cascade testing compared with population screening.** People tested per young carrier found by cascade testing of relatives and by population screening of controls under 40 outside the cascade families, with the fold difference and bootstrap 95% confidence intervals over index families (1,000 replicates).

**Supplementary Table 9e | Recessive genes and the UAE premarital screening panel.** Recessive genes with QVs on and off the UAE premarital screening (PMS) gene list: number of genes, heterozygous carriers and biallelic genotypes (in all participants and in cases). Off-panel genes are listed in full, alphabetically.

**Supplementary Table 10 | Condition code lists.** ICD-10 and ICD-9 source codes, procedure codes and description patterns used to define indications and comorbidities in PhenoEGP, with exclusions and confirmation rules.

**Supplementary Table 11 | Sequencing platforms.** a, Composition, CKD prevalence and adjusted odds of CKD by platform, for the 193,085 analysed genomes with a recorded sequencing platform. b, Tier A compatible genotypes in the whole cohort and within each platform, with Cochran's Q across platforms; the platform rows cover the same 193,085 genomes, so they sum to less than the whole-cohort rows (198,862). c, Mendelian error rates in trios for autosomal QC-passing and QC-failing variants with trio genotypes; the 168 failing variants shown are a subset of the 174 removed by the Mendelian check. d, Variants with heterogeneous carrier frequency across platforms and those removed by quality control.

**Supplementary Table 12 | Family reconstruction and relationship quality control.** Relationship files from the EGP family reconstruction (KING), checked against genotype data: rare-variant sharing by degree of relationship against Mendelian expectation, homozygous-call checks in parent-offspring pairs and full siblings, consistency of recorded parents and ages, sibship structure, sibling recurrence, and within-sibship odds ratios in all and in strictly confirmed sibships (Mantel-Haenszel).

**Supplementary Table 13 | Panel genes: mode of inheritance and mechanism group.** Mode of inheritance from GenCC with curated overrides, the counting rule for a compatible genotype, and mechanism group from the disorder listed by Groopman et al., for the 625 panel genes as listed by Groopman et al. and 7 further genes of the inheritance map. Panel status marks the 606 analysed panel genes (GNASGAS1 as GNAS-AS1 in the panel BED), the 19 with no coordinates in the panel BED, most of them listed under superseded symbols (for example C5orf42, now CPLANE1), and the 7 further genes, which are not on the panel (their symbols come from annotation of variants inside panel-gene coordinates). Eight analysed genes without an inheritance assignment had no qualifying variants. Kidney-primary group (Groopman-mapped) marks genes whose mapped mechanism group is kidney-primary, the gene sets of the sensitivity analysis (Methods). Pre-specified kidney-primary marks the 113 panel genes of the 127-gene family listed before analysis, the family of the kidney-family FDR (Supplementary Table 3, Fig. 2a) and of the pre-specified gene sets in Supplementary Table 4.

**Supplementary Table 14 | Gene sets and exclusion lists.** Gene sets used in the analyses: the six supported genes and the candidate genes; genes with a gene-specific therapy (25) or a gene-specific management change (26), with the therapy or change, used to count carriers whose genotype changes management; and genes or alleles excluded from clinical-grade or actionable genotypes, with the reason.
